# SG70: a deeply phenotyped Asian aging resource integrating life-course epidemiology, biological aging and intrinsic capacity

**DOI:** 10.64898/2026.11.28.26369196

**Authors:** Sheng Fong, Anastasiia A. Nefedova, Yi Ern Chew, Djakim D. Latumalea, Kirill A. Denisov, Jijuan Zhang, Hancheng Yu, Benjamin Yi Liang Goh, Lieng Hsi Ling, Yap Seng Chong, Jan Gruber, Woon-Puay Koh

## Abstract

Deeply phenotyped cohorts linking life-course exposures with late-life health remain limited in Asian populations. Here we present SG70, a cohort of 1,165 community-dwelling older Chinese adults nested within the Singapore Chinese Health Study. SG70 integrates more than three decades of prospective epidemiological and lifestyle data with intrinsic capacity assessments, clinical biomarkers, multimodal imaging, wearable-derived physiology, stored biospecimens and electronic health record linkage. Exemplar analyses establish cohort-specific intrinsic capacity reference centiles, identify interpretable biological aging axes across populations, connect these axes with cardiac and vascular abnormalities, and relate historical dietary exposures to late-life biological aging and functional capacity. By combining routine clinical biomarkers with directly measured functional capacity, this framework characterizes biological and functional heterogeneity using measurements relevant to clinical assessment. SG70 provides a resource for investigating life-course determinants of healthy aging and evaluating the clinical utility of integrated biological and functional assessments.

## Main

Extending healthspan while preserving functional independence depends on understanding why some individuals maintain physiological reserve and function into old age whereas others experience earlier decline and disease. Population-based cohorts have advanced understanding of aging and its determinants across diverse populations^1–6^. A central challenge is to connect exposures measured prospectively over decades with biological and functional differences observed in later life, as the necessary combination of data is not routinely available. Addressing this challenge requires resources that link long-term exposure histories with detailed physiological measurements and multidomain assessments of functional capacity within the same individuals. Such integration enables investigation of how historical exposures relate to late-life function and which physiological patterns accompany these relationships.

Intrinsic capacity (IC), introduced by the World Health Organization (WHO), provides a framework for characterizing the physical and mental capacities relevant to healthy aging^7^. It encompasses cognition, locomotion, psychological well-being, sensory function and vitality^8^. Age- and sex-specific reference centiles can contextualize an individual’s capacity relative to peers within a defined population^9,10^. IC has also been proposed as a clinically meaningful outcome for geroscience trials, reflecting the importance of preserving function alongside preventing disease^11^.

Complementary biological assessments can help characterize physiological variation and potentially explain differences in function. Clinical biomarker-based measures of biological age are one such approach. They integrate information across physiological systems, while models with interpretable components allow distinct and shared physiological correlates of functional capacity to be examined^12,13^. Studying these measures alongside IC can therefore help connect historical exposures with both biological and functional dimensions of aging.

Diet provides an informative exemplar for the utility of this approach. Healthier dietary patterns have been associated with lower risks of cardiovascular disease, cognitive impairment, physical frailty, disability and mortality^14–18^. However, cross-sectional assessments alone cannot distinguish sustained adherence from dietary improvement or deterioration. Repeated assessments are needed to characterize these histories, while detailed baseline dietary data allow comparisons across dietary indices measured decades before late-life outcomes. Combining longitudinal dietary histories and baseline indices with biological assessments can clarify how the timing and persistence of dietary patterns relate to biological aging and functional capacity, while recognizing that later dietary behavior may itself be influenced by health and functional limitations.

Here, we introduce SG70, a deeply phenotyped cohort of community-dwelling older Chinese adults nested within the Singapore Chinese Health Study (SCHS). SG70 connects more than three decades of prospective epidemiological and lifestyle data with comprehensive late-life phenotyping. We illustrate its utility by establishing cohort-specific IC reference centiles, relating biological aging measures to functional capacity and cardiac and vascular abnormalities, and investigating both longitudinal dietary trajectories and dietary quality assessed approximately three decades earlier. These exemplar analyses draw on selected components of a broader resource designed to investigate life-course determinants of healthy aging. Stored biospecimens, ongoing repeat assessments and continued health record linkage provide opportunities for molecular characterization, tracking changes in biological aging metrics and functional capacity, and longitudinal ascertainment of clinical outcomes.

## Results

### SG70 links deep late-life phenotyping with more than three decades of prospective life-course data

Between 2021 and 2025, 1,165 SG70 participants completed home-based assessments, and 1,111 completed all four center-based visits (Fig. 1a). Assessments encompassed IC, physical and cognitive function, cardiovascular and metabolic health, body composition, and oral and gut health (Fig. 1b). Multimodal phenotyping included brain magnetic resonance imaging (MRI), echocardiography, vascular imaging, liver transient elastography, dual-energy x-ray absorptiometry and intraoral scanning, complemented by 15-28 days of wearable-derived physiological monitoring. Blood, urine, saliva, mouthwash and stool samples were collected for clinical testing and biobanking, supporting future genomic, epigenetic, proteomic, metabolomic, immunological and microbiome analyses. Assessment-specific sample sizes and biospecimen availability are summarized in Supplementary Table 1.

**Fig. 1:**
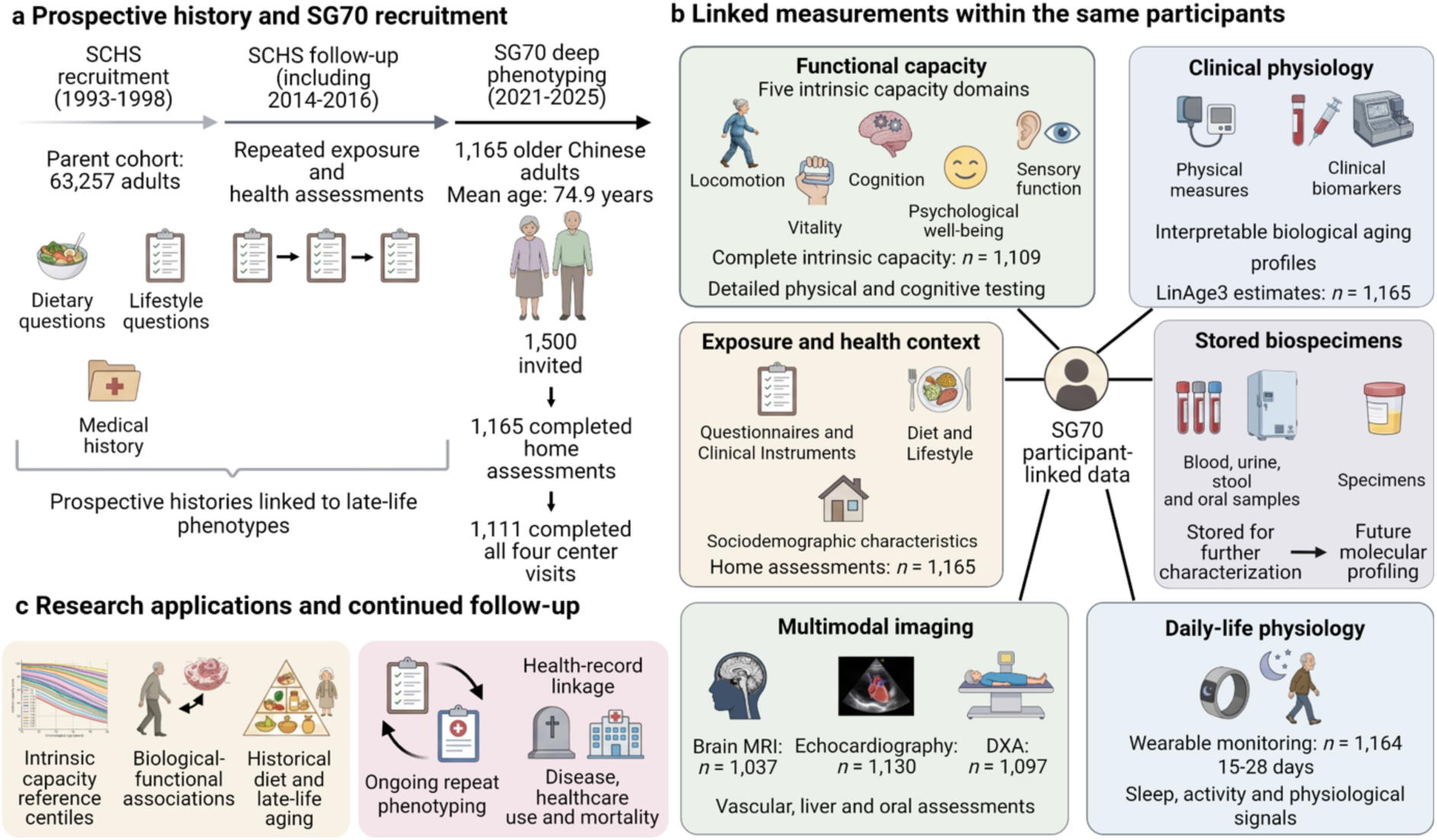
Overview of the SG70 resource. **a,** Study timeline and recruitment of SG70 participants from the Singapore Chinese Health Study (SCHS), linking prospective exposure data collected since recruitment in 1993-1998 with deep late-life phenotyping in 2021-2025. **b,** Participant-linked assessments of functional capacity, clinical physiology, exposure and health characteristics, complemented by stored biospecimens, multimodal imaging and wearable-derived physiology. Sample sizes indicate availability for selected assessments; participants with available data may differ across modalities. A detailed inventory is provided in Supplementary Table 1. **c,** Exemplar research applications and ongoing follow-up through repeat phenotyping and health record linkage, supporting investigation of historical exposures, biological and functional aging, and subsequent clinical outcomes. MRI, magnetic resonance imaging; DXA, dual-energy x-ray absorptiometry. Created in BioRender. Fong, S. (2026) https://BioRender.com/whjgmz9.

Participants had a mean age of 74.9 ± 2.6 years, 53.4% were women and 67% had completed secondary education (10 years) or higher. Common conditions included hyperlipidemia (70.0%), hypertension (61.3%), arthritis (35.2%), diabetes mellitus (26.2%) and chronic heart disease (11.5%) (Table 1). Historical data collected across SCHS assessments since recruitment in 1993-1998 provide information on dietary and lifestyle exposures, sociodemographic characteristics and health status. Ongoing repeat phenotyping supports assessment of changes in biological and functional aging, while continued linkage with national electronic health records enables ascertainment of mortality, incident disease, hospitalizations and healthcare utilization (Fig. 1c).

**Table 1.**
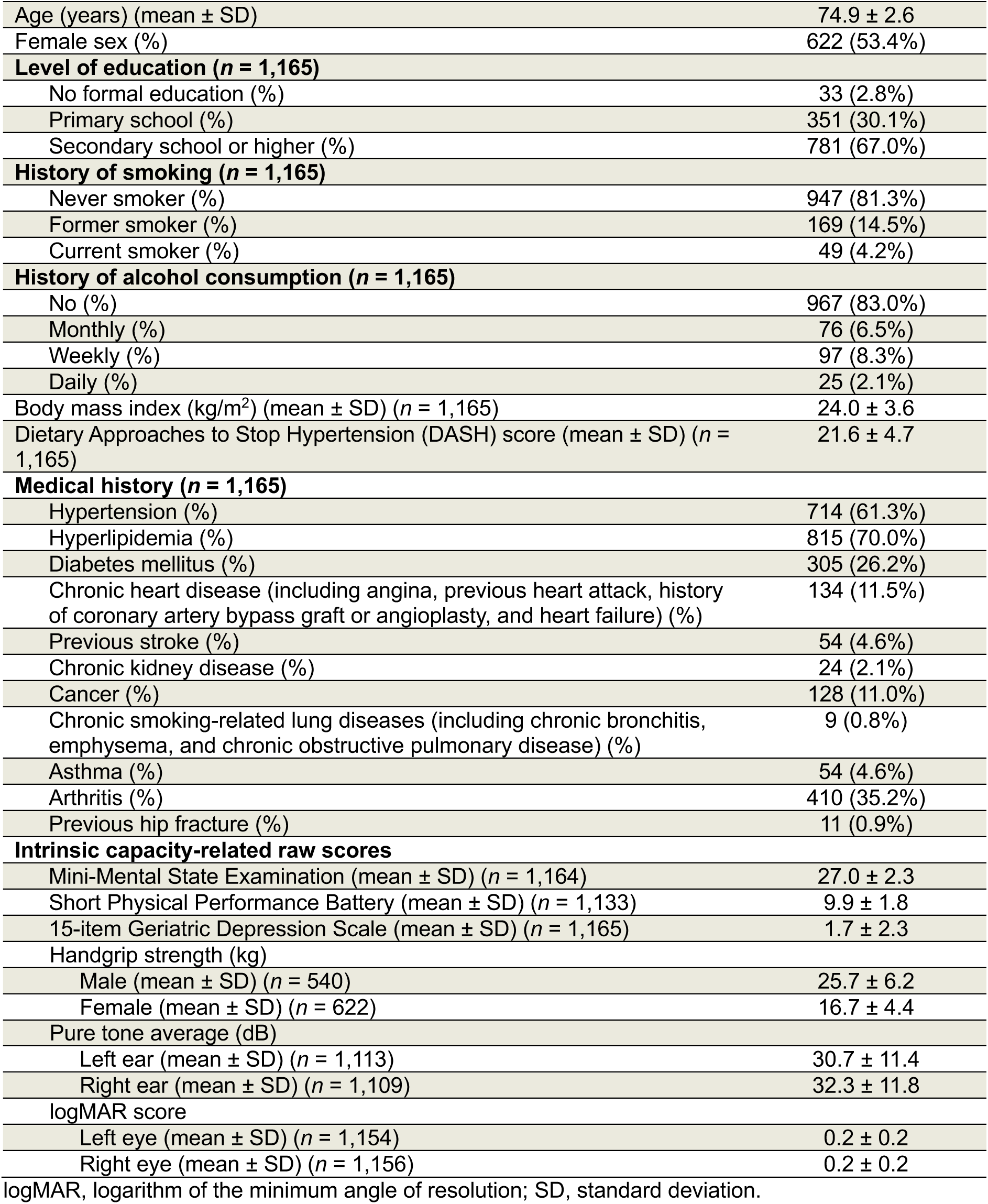
Selected participant characteristics at SG70 assessment.

### Intrinsic capacity reference centiles provide cohort-specific benchmarks for older adults of Chinese ancestry

SG70 marked the first implementation of the IC framework within the SCHS. We generated age- and sex-specific reference curves spanning the 3rd to 97th centiles for IC, expressed on a 0-100 scale, to characterize functional capacity among community-dwelling older adults of Chinese ancestry in Singapore (Fig. 2a and Supplementary Fig. 1).

**Fig. 2:**
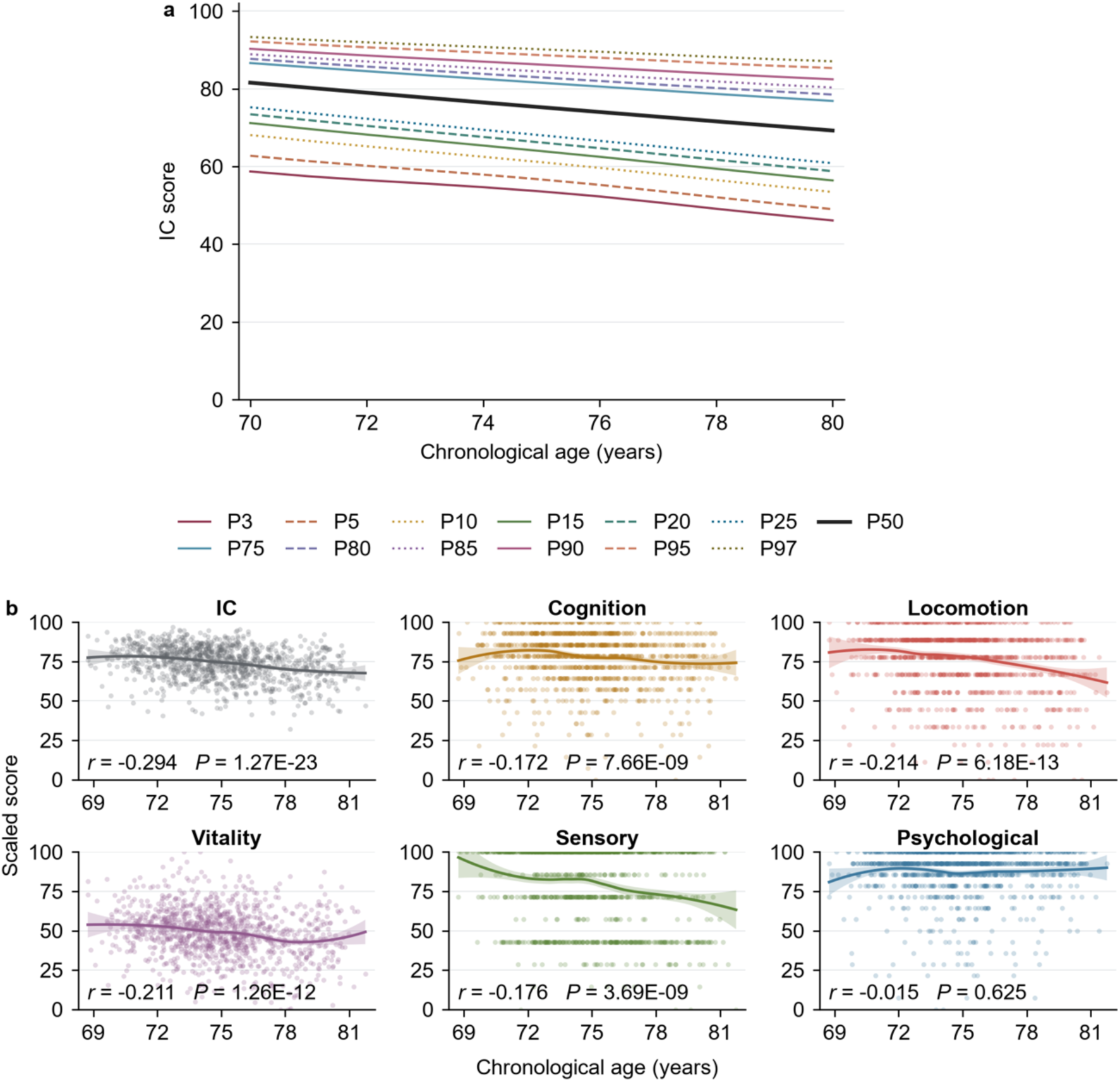
Intrinsic capacity (IC) reference centiles in SG70. Analyses included 1,109 participants with complete IC domain data (513 men and 596 women). **a,** Age-specific reference centiles estimated using generalized additive models for location, scale and shape, fitted over the full available age range. Displayed curves span the 3rd-97th centiles. **b,** Associations of chronological age with IC and its five domains. Points represent participants. Lines show locally estimated scatterplot smoothing fits with shaded 95% confidence intervals. Spearman correlation coefficients and two-sided *P* values are shown.

IC was lower at older ages, with similar patterns in sex-stratified analyses. Its dispersion also widened with age, indicating greater heterogeneity in functional capacity among older participants. Analogous to pediatric growth charts, these cohort-specific centiles provide a framework for assessing an individual’s functional capacity relative to that of age- and sex-matched peers.

The constituent domains showed distinct age-related patterns (Fig. 2b and Supplementary Fig. 2). Locomotion and vitality showed the strongest associations with older age, followed by sensory function and cognition. Psychological well-being was not significantly associated with age. These differences highlight the multidimensional nature of functional aging in later life.

### Life-course dietary data illustrate the value of longitudinal linkage for understanding functional aging

To illustrate how SG70 links life-course exposures to late-life functional capacity, we examined dietary quality assessed using Dietary Approaches to Stop Hypertension (DASH) scores at SCHS baseline (1993-1998), follow-up 3 (2014-2016) and the SG70 assessment (2021-2025). DASH scores showed broadly similar distributions across assessments, with median scores of 21 at baseline and follow-up 3 and 22 at SG70 (Supplementary Fig. 3). In multivariable analyses, associations with IC and its constituent domains were generally stronger for more recent dietary assessments (Fig. 3a and Supplementary Table 2). After Benjamini-Hochberg false discovery rate (FDR) correction, follow-up 3 DASH was associated with IC and the vitality and psychological well-being domains, whereas contemporaneous SG70 DASH was associated with IC and four of its five domains.

**Fig. 3:**
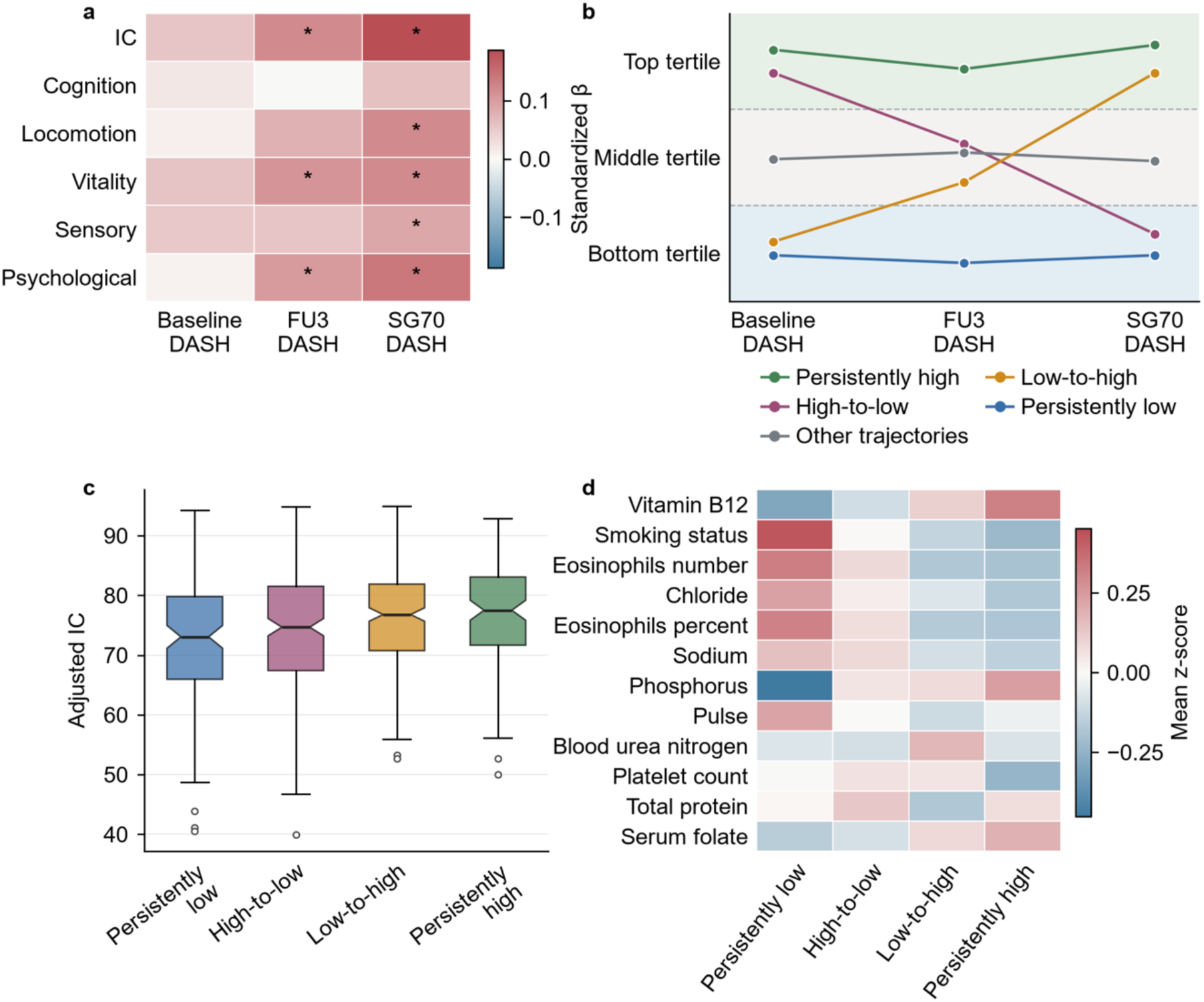
Longitudinal dietary trajectories are associated with intrinsic capacity (IC) and clinical profiles. **a,** Associations of Dietary Approaches to Stop Hypertension (DASH) scores at baseline (1993-1998), follow-up 3 (FU3; 2014-2016) and the SG70 assessment (2021-2025) with IC and its domains (*n* = 885). Heatmap values are standardized regression coefficients from models adjusted for age, sex, education level, smoking status, alcohol consumption and housing type. Asterisks indicate Benjamini-Hochberg FDR-adjusted *P* < 0.05 across 18 associations. **b,** Classification of longitudinal DASH trajectories using tertiles defined separately at each assessment: persistently high, highest tertile at all three assessments (*n* = 114); high-to-low, SG70 tertile below baseline (*n* = 233); other trajectories, all remaining patterns (*n* = 171); low-to-high, SG70 tertile above baseline (*n* = 237); and persistently low, lowest tertile at all three assessments (*n* = 130). Lines illustrate representative trajectories, not individual participants. **c,** Covariate-adjusted IC across the four persistent or directionally changing groups (*n* = 714). Inference was based on a raw-IC linear regression model with the same covariates as in **a**. The overall group effect was assessed by Type II analysis of variance (*F*(3,696) = 6.10, *P* = 4.2E-04); pairwise contrasts used two-sided *P* values without multiplicity correction. Participant-level covariate-adjusted IC values are shown for visualization (Methods). Notched boxes show medians, interquartile ranges and approximate 95% confidence intervals around medians; whiskers extend to the most extreme values within 1.5 times the interquartile range of the box limits. Points beyond the whiskers indicate outliers. **d,** Clinical and laboratory measures with FDR-adjusted *P* < 0.05 across 61 age- and sex-adjusted omnibus group tests. Colors represent observed group mean z-scores; red and blue indicate values above and below the measure-specific analytic sample mean, respectively. Sample sizes range from 695 to 759 for the measures shown. FDR, false discovery rate.

We classified dietary histories into persistently high or persistently low DASH adherence, upward (“low-to-high”) or downward (“high-to-low”) shifts in assessment-specific DASH tertiles, and other trajectories (Fig. 3b). Women comprised 67.5% of the persistently high adherence group, whereas men comprised 71.5% of the persistently low adherence group. Comparisons of IC focused on the four persistent or directionally changing groups.

IC differed across the four DASH trajectory groups after adjustment for sex and other demographic, socioeconomic and lifestyle covariates (Fig. 3c). Participants with persistently high DASH adherence had higher adjusted IC than those with persistently low adherence (*P* = 4.2E-04) or high-to-low adherence (*P* = 0.012). Similarly, participants with low-to-high adherence had higher adjusted IC than those with persistently low adherence (*P* = 4.3E-04) or high-to-low adherence (*P* = 0.021). Adjusted IC did not differ significantly between the persistently high and low-to-high groups (*P* = 0.49). Together with the time-specific analyses, these findings suggest that recent dietary quality was more closely associated with current functional capacity than earlier dietary quality, and that improvement in relative DASH adherence over time may be associated with better late-life function.

To explore the physiological profiles accompanying these differences, we compared 61 clinical and laboratory measures across the trajectory groups. Twelve differed after age and sex adjustment and FDR correction (Fig. 3d and Supplementary Table 3). Descriptive group means showed that the persistently high adherence group had higher vitamin B12, folate and phosphorus concentrations, lower eosinophil counts and percentages, lower sodium and chloride concentrations, lower pulse and platelet counts, and lower smoking status scores than the persistently low group. For vitamin B12, folate, eosinophils, sodium and chloride, the low-to-high group resembled the persistently high group, whereas the high-to-low group generally showed intermediate values. Blood urea nitrogen and total protein also differed across groups but did not follow a consistent adherence gradient.

These profiles linked dietary trajectories to variation across several physiological systems and smoking behavior. However, the single-variable analyses did not establish how these differences related to the multisystem functional variation captured by IC. We therefore examined whether integrating clinical biomarkers within a biological aging framework could provide further insight.

### Biological aging is associated with functional aging across independent cohorts

We applied LinAge3, a clinical aging clock that converts estimated mortality risk into a risk-equivalent biological age^13,19^. ΔLinAge3 was defined as biological age minus chronological age. Participants were classified as biologically younger (ΔLinAge3 ≤ -7 years) or biologically older (ΔLinAge3 ≥ +7 years), using thresholds approximating one mortality rate doubling time (MRDT) in the Singapore population^20^.

For cross-cohort comparison, we selected 542 National Health and Nutrition Examination Survey (NHANES) IV participants from the 1999-2002 waves using sex-specific age-range restrictions based on SG70. The NHANES IV cohort comprised 281 men and 261 women, with a mean age of 74.7 ± 4.0 years. SG70 comprised 1,165 participants, including 543 men and 622 women, with a mean age of 74.9 ± 2.6 years. Distributions of gait speed, knee peak force and worst ankle-brachial index (ABI) were broadly similar between cohorts (Supplementary Fig. 4).

Biologically older participants generally had poorer physical and vascular function relative to age-expected values (Fig. 4a-f). In NHANES IV, they had lower gait speed (*P* = 7.40E-06) and worst ABI (*P* = 0.0128), whereas knee peak force did not differ significantly (*P* = 0.39). In SG70, biologically older participants had lower gait speed (*P* = 2.45E-05), knee peak force (*P* = 0.00895) and worst ABI (*P* = 0.00639). The concordant gait speed and ABI associations across cohorts supported their reproducibility despite differences in ancestry, geography, assessment period and phenotyping protocols.

**Fig. 4:**
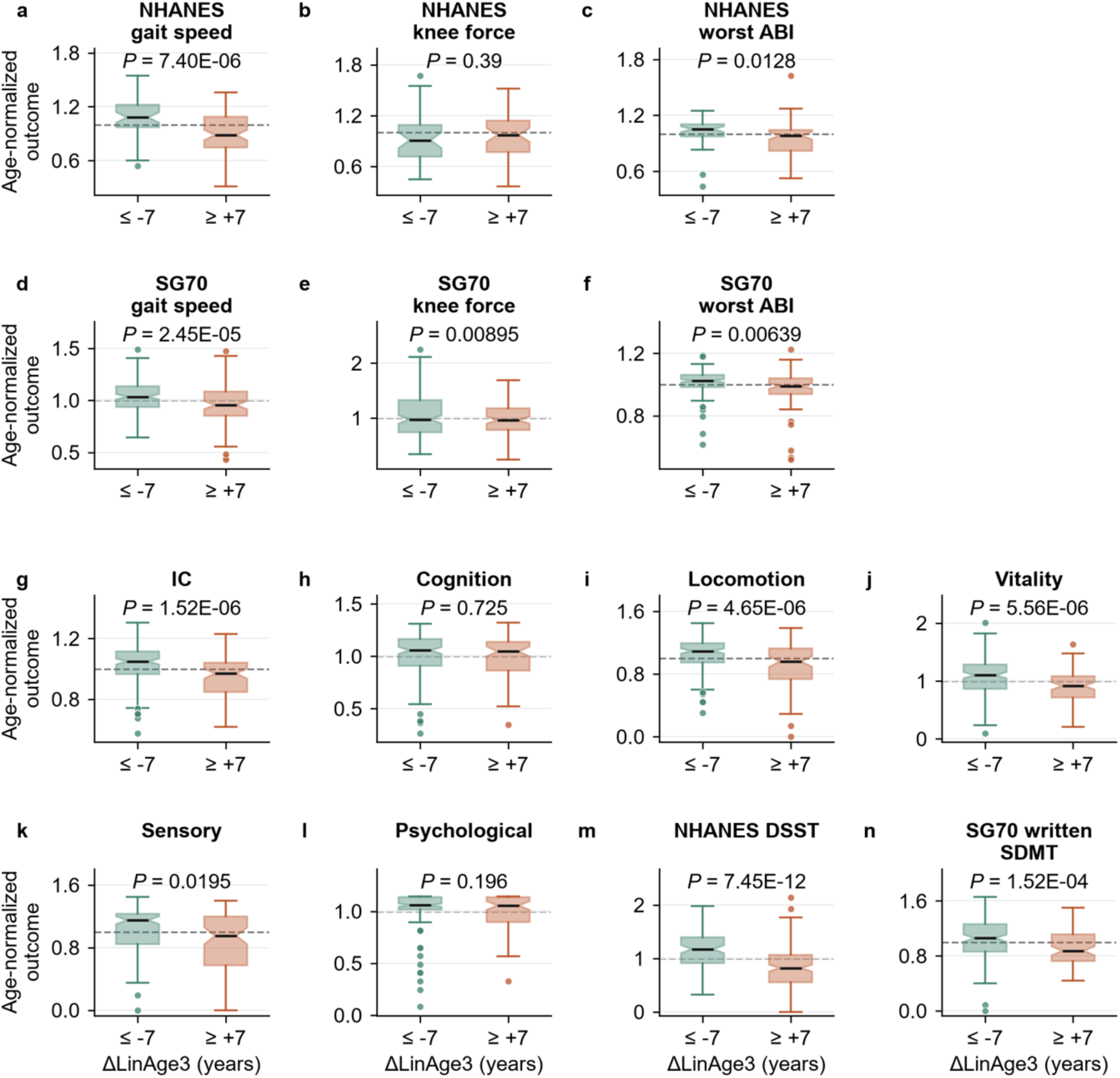
LinAge3 is associated with multidomain functional aging across cohorts. Age-normalized outcomes are compared between biologically younger (ΔLinAge3 ≤ -7 years) and biologically older (ΔLinAge3 ≥ +7 years) participants. NHANES IV participants were selected using sex-specific age-range restrictions based on SG70. Sample sizes below are reported as biologically younger versus biologically older. **a-f,** Gait speed in NHANES IV (**a**; *n* = 46 versus 88) and SG70 (**d**; *n* = 156 versus 88), knee peak force in NHANES IV (**b**; *n* = 39 versus 51) and SG70 (**e**; *n* = 155 versus 92), and worst ankle-brachial index (ABI) in NHANES IV (**c**; *n* = 46 versus 76) and SG70 (**f**; *n* = 148 versus 85). **g-l,** intrinsic capacity (IC; **g**), cognition (**h**), locomotion (**i**), vitality (**j**), sensory function (**k**) and psychological well-being (**l**) in SG70 (*n* = 151 versus 83 in each panel). **m,n,** Digit Symbol Substitution Test (DSST) performance in NHANES IV (**m**; *n* = 105 versus 166) and written Symbol Digit Modalities Test (SDMT) performance in SG70 (**n**; *n* = 142 versus 88). Outcomes are expressed as observed-to-age-predicted ratios; dashed horizontal lines mark the age-expected value of 1. *P* values were obtained from sex-adjusted linear regression models. Notched boxes show medians, interquartile ranges and approximate 95% confidence intervals around medians; whiskers extend to the most extreme values within 1.5 times the interquartile range of the box limits. Points beyond the whiskers indicate outliers.

In SG70, biologically older participants also had significantly lower age-normalized IC than biologically younger participants (*P* = 1.52E-06; Fig. 4g). Among its constituent domains, locomotion (*P* = 4.65E-06), vitality (*P* = 5.56E-06) and sensory function (*P* = 0.0195) were lower, whereas cognition (*P* = 0.725) and psychological well-being (*P* = 0.196) did not differ significantly (Fig. 4h-l).

Performance on the Mini-Mental State Examination, used to assess the IC cognitive domain, was generally preserved in SG70. We therefore examined whether cognitive processing speed differed by biological age. Biologically older participants performed more poorly relative to age-expected values on both the Digit Symbol Substitution Test (DSST) in NHANES IV (*P* = 7.45E-12) and the written Symbol Digit Modalities Test (SDMT) in SG70 (*P* = 1.52E-04; Fig. 4m,n). These findings suggest that processing speed measures capture cognitive variation associated with biological aging that may not be evident on global cognitive screening.

Together, these findings demonstrate that integrating routine clinical biomarkers into the LinAge3 biological aging framework captures functional variation beyond that explained by chronological age alone. Beyond IC, biological aging was associated with locomotor performance, vascular function, vitality, sensory function and cognitive processing speed, with several associations reproduced across two independent population-based cohorts.

### Distinct and shared biological aging axes map to intrinsic capacity and cognitive processing speed

To test whether physiological axes learned in NHANES retain informative associations in an independent cohort, we projected SG70 biomarker profiles into the fixed, sex-specific LinAge3 principal component (PC) space derived in NHANES, using the original preprocessing and scoring models. We then examined associations of these NHANES-defined PC scores with functional outcomes in SG70. After adjustment for chronological age, several PCs showed outcome-specific adverse associations surviving FDR correction: PC2M was associated with cognitive processing speed, whereas PC9M and PC10F were associated with vitality (Fig. 5a and Supplementary Table 4).

**Fig. 5:**
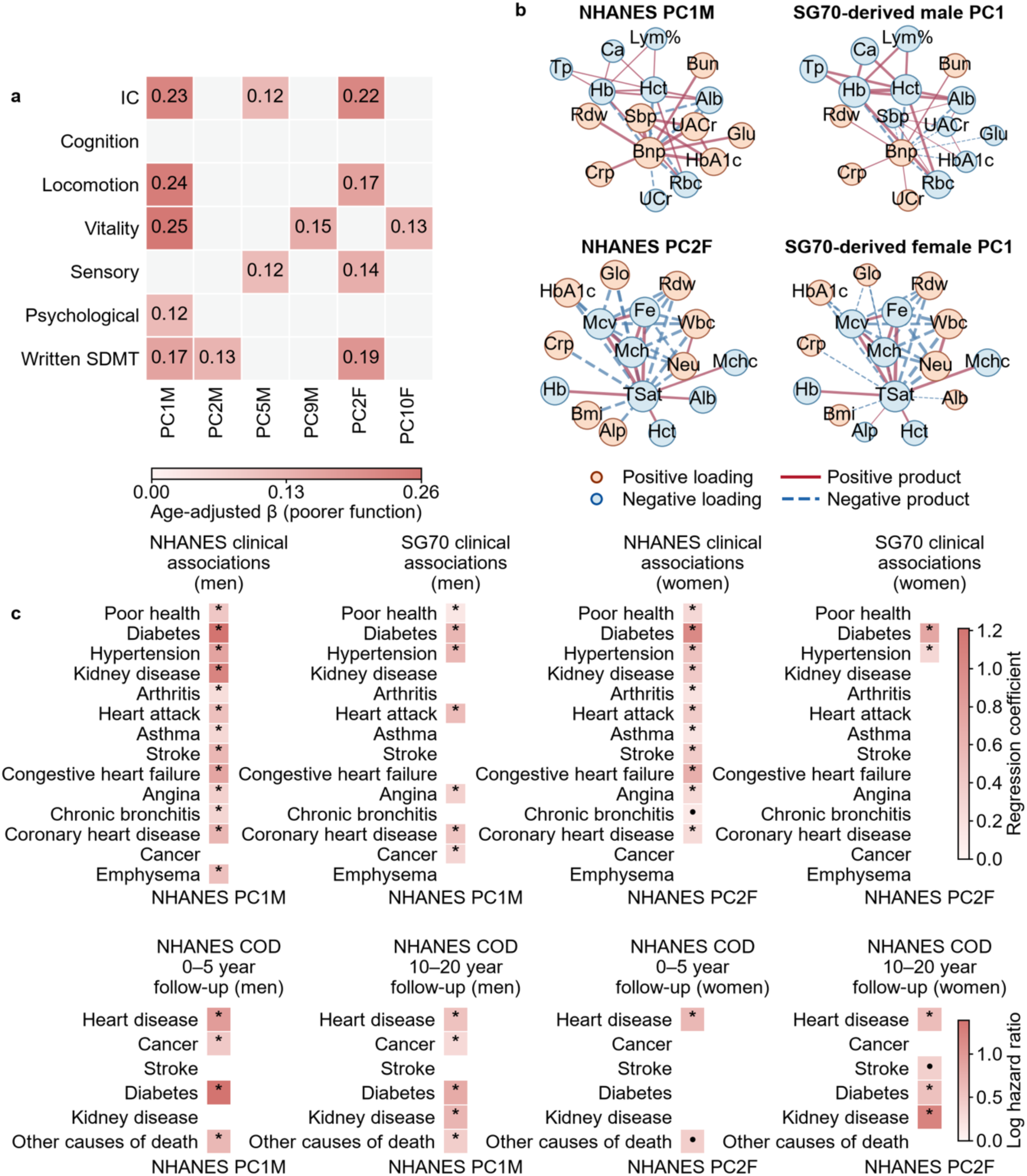
Distinct and shared biological aging axes are associated with intrinsic capacity (IC) and cognitive processing speed. **a,** Age-adjusted associations of NHANES-derived LinAge3 principal components (PCs; M, men; F, women) with IC, its domains and written Symbol Digit Modalities Test (SDMT) performance in SG70. Values are standardized coefficients from sex-specific linear regression models fitted to sign-reversed functional outcomes, so that positive coefficients indicate poorer function with increasing PC score. Analyses included 513 men and 596 women for IC and 514 men and 579 women for written SDMT. Only positive associations with Benjamini-Hochberg FDR-adjusted *P* < 0.05 within each sex are shown. PCs without such associations are omitted. **b,** Loading-based networks compare NHANES PCs with PCs derived independently from all 58 LinAge3 inputs in SG70 men (*n* = 458) and women (*n* = 467). Each network pair shows the biomarkers with the eight most positive and eight most negative loadings on the corresponding NHANES PC. Node size and color indicate loading magnitude and sign. Edge width and line style indicate the magnitude and sign of the product of the paired biomarkers’ loadings within each cohort. **c,** Age-adjusted associations of NHANES PC1M in men and PC2F in women with clinical outcomes in both cohorts (top) and cause-specific mortality in NHANES (bottom). Colors represent log odds ratios for clinical conditions, standardized coefficients for poorer self-rated health and log hazard ratios for mortality, all per 1-standard-deviation increase in PC score. Only positive associations with nominal *P* < 0.05 are shown. Asterisks indicate FDR-adjusted *P* < 0.05. Dots indicate nominal significance only. Blank cells include non-estimable associations. Full estimates are provided in Supplementary Tables 5 and 6. COD, cause of death; FDR, false discovery rate; Alb, albumin; Alp, alkaline phosphatase; Bmi, body mass index; Bnp, N-terminal pro-brain natriuretic peptide; Bun, blood urea nitrogen; Ca, calcium; Crp, C-reactive protein; Fe, iron; Glo, globulin; Glu, glucose; Hb, hemoglobin; HbA1c, glycohemoglobin; Hct, hematocrit; Lym%, lymphocyte percentage; Mch, mean corpuscular hemoglobin; Mchc, mean corpuscular hemoglobin concentration; Mcv, mean corpuscular volume; Neu, neutrophils; Rbc, red blood cell count; Rdw, red cell distribution width; Sbp, systolic blood pressure; Tp, total protein; TSat, transferrin saturation; UACr, urine albumin-to-creatinine ratio; UCr, urine creatinine; Wbc, white blood cell count.

Other PCs were associated with multiple outcomes (Fig. 5a and Supplementary Table 4). In men, PC1M was associated with IC, locomotion, vitality, psychological well-being and cognitive processing speed, whereas PC5M was associated with IC and sensory function. In women, PC2F was associated with IC, locomotion, sensory function and cognitive processing speed. These patterns identified distinct and shared physiological correlates of functional capacity beyond chronological age.

We focused on NHANES PC1M in men and PC2F in women because they were the highest-ranked PCs in the respective sex-specific LinAge3 mortality models. To determine whether their biomarker patterns could be independently recovered in SG70, we performed principal component analysis separately in SG70 men and women. Across all 58 LinAge3 inputs, NHANES PC1M aligned most closely with SG70-derived male PC1 (absolute cosine similarity = 0.502), and NHANES PC2F aligned most closely with SG70-derived female PC1 (absolute cosine similarity = 0.822). Both comparisons indicate appreciable directional correspondence in the 58-dimensional biomarker space, particularly in women. Under an isotropic random-orientation benchmark, the probabilities of achieving at least these absolute cosine similarities with any of 58 orthogonal axes are approximately 0.003 in men and 8.5E-14 in women. This correspondence in biomarker loadings is also illustrated by the loading-based networks in Fig. 5b.

The corresponding male axes were characterized by a pattern of biomarker loadings reflecting cardiovascular stress (N-terminal pro-brain natriuretic peptide), renal function (urine albumin-to-creatinine ratio and blood urea nitrogen), cardiometabolic function (systolic blood pressure and glycohemoglobin), inflammation (C-reactive protein), and nutritional and hematologic status (albumin and hematologic indices) (Fig. 5b). To compare clinical associations across cohorts, we projected the LinAge3 input profiles of SG70 men onto NHANES PC1M and those of SG70 women onto NHANES PC2F. In men, higher PC1M scores were associated with poorer self-rated health, diabetes, hypertension, a history of heart attack, angina and coronary heart disease in both cohorts after FDR correction. Additional associations included kidney disease, arthritis and respiratory conditions in NHANES and a history of cancer in SG70 (Fig. 5c and Supplementary Table 5). In NHANES men, higher PC1M scores were also associated with higher hazards of death from heart disease, cancer, diabetes and other causes during both the 0-5-year and 10-20-year follow-up windows, and from kidney disease during the 10-20-year window, after FDR correction (Fig. 5c and Supplementary Table 6). These findings supported a cardiovascular-kidney-metabolic (CKM) interpretation of the male axis and indicated broader associations with mortality.

The loading patterns of the corresponding female axes linked iron metabolism and erythropoiesis with cardiometabolic function (Fig. 5b). In women, higher PC2F scores were associated with diabetes and hypertension in both cohorts after FDR correction. In NHANES women, PC2F was also associated with kidney disease, several cardiovascular conditions, arthritis, asthma and poorer self-rated health (Fig. 5c and Supplementary Table 5). Higher PC2F scores in NHANES women were associated with higher hazards of death from heart disease during both follow-up windows and from diabetes and kidney disease during the 10-20-year window, after FDR correction (Fig. 5c and Supplementary Table 6). The biomarker patterns and clinical associations supported a CKM-related interpretation of the female axis, with prominent iron-related and hematologic variation.

In both sexes, corresponding biomarker patterns emerged independently in NHANES and SG70. The NHANES-derived axes were associated with functional capacity in SG70, clinical conditions in both cohorts and subsequent cause-specific mortality in NHANES, supporting their physiological relevance.

### Biological aging axes are associated with cardiac and vascular abnormalities

To examine whether the CKM-related physiological patterns identified in NHANES were reflected in directly measured cardiovascular phenotypes in SG70, we evaluated associations of NHANES-derived PC1M in men and PC2F in women with cardiac and vascular measures not used to derive these axes. Outcomes comprised impaired global longitudinal strain (GLS), high carotid-femoral pulse wave velocity (cfPWV), high bilateral mean cardio-ankle vascular index (CAVI) and low ABI. The highest sex-specific PC quintile had the greatest observed prevalence of each abnormality in both men and women (Fig. 6a-d).

**Fig. 6:**
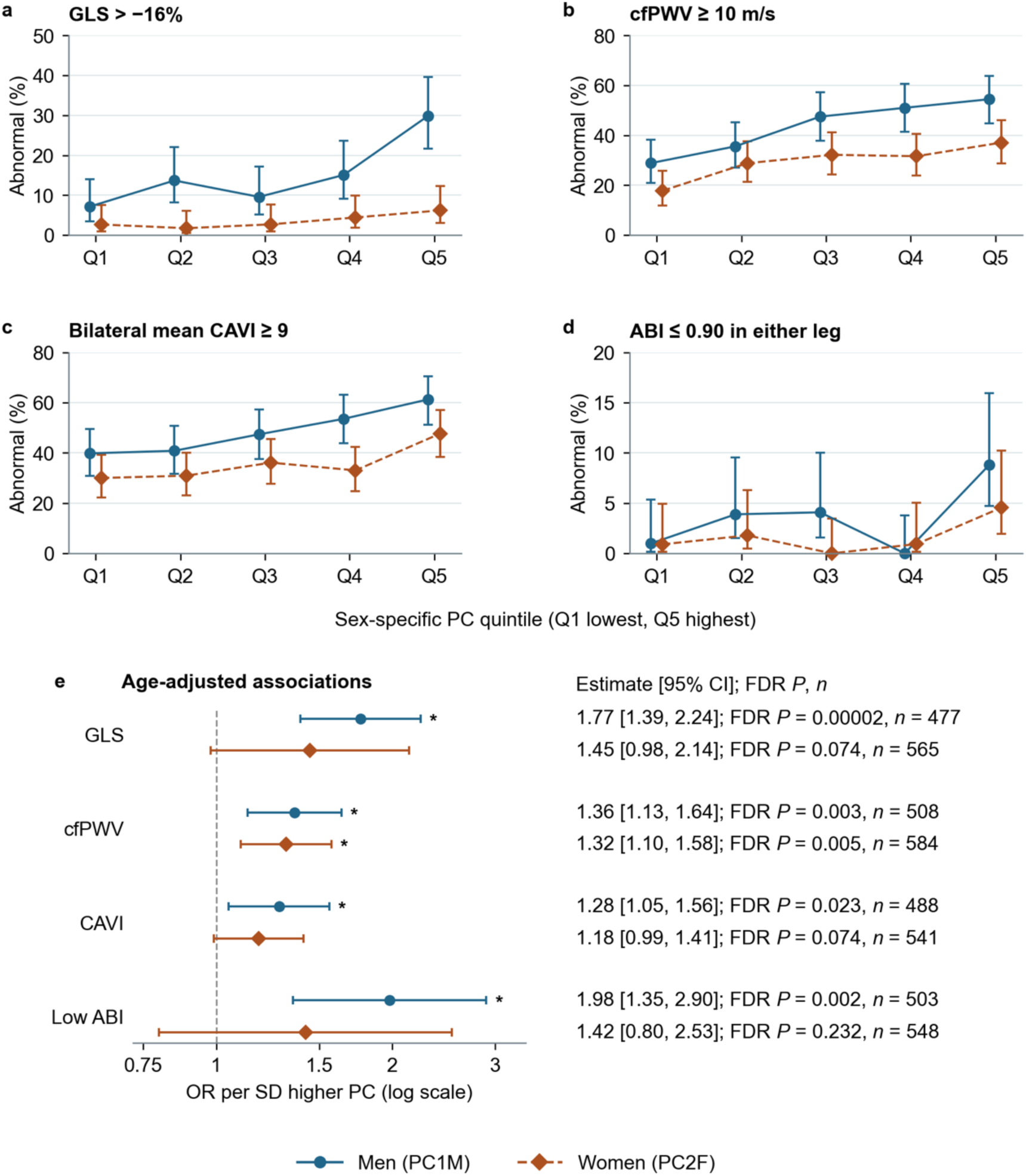
Biological aging axes are associated with cardiac and vascular abnormalities in SG70. Analyses used NHANES-derived PC1M in men and PC2F in women. **a-d,** Observed percentages with impaired global longitudinal strain (GLS; **a**), high carotid-femoral pulse wave velocity (cfPWV; **b**), high bilateral mean cardio-ankle vascular index (CAVI; **c**) and low ankle-brachial index (ABI; **d**) across sex-specific principal component (PC) quintiles, using the thresholds shown. Points and bars indicate percentages and Wilson 95% confidence intervals (CIs). **e,** Age-adjusted odds ratios (ORs) per 1-standard-deviation (SD) increase in PC score from sex-specific logistic regression, with Wald 95% CIs. Outcome-specific sample sizes are shown in **e**. Displayed *P* values are from two-sided Wald tests with Benjamini-Hochberg FDR correction across eight associations. Asterisks indicate FDR-adjusted *P* < 0.05. CIs were not adjusted for multiplicity. FDR, false discovery rate.

After adjustment for chronological age, higher PC1M scores in men were associated with all four abnormalities. Per 1-standard-deviation increase in PC1M, the odds ratios were 1.77 for impaired GLS (95% confidence interval [CI], 1.39 to 2.24), 1.36 for high cfPWV (95% CI, 1.13 to 1.64), 1.28 for high CAVI (95% CI, 1.05 to 1.56) and 1.98 for low ABI (95% CI, 1.35 to 2.90). All four associations survived FDR correction across the eight sex-specific outcome associations (Fig. 6e). In women, higher PC2F scores were associated with high cfPWV after age adjustment and FDR correction (odds ratio per 1-standard-deviation increase, 1.32; 95% CI, 1.10 to 1.58; FDR-adjusted *P* = 0.005). Associations with impaired GLS, high CAVI and low ABI were directionally consistent but did not reach statistical significance (Fig. 6e).

When the cardiovascular measures were analyzed continuously, all eight associations were directionally consistent with the threshold-based analyses (Supplementary Table 7). In men, higher PC1M scores were associated with less negative GLS, higher cfPWV and CAVI, and lower ABI after FDR correction. In women, higher PC2F scores remained associated with higher cfPWV. The only additional association to survive FDR correction was between higher PC2F scores and less negative GLS in women. Each 1-standard-deviation increase in PC2F was associated with a 0.246-percentage-point higher (less negative) GLS (95% CI, 0.072 to 0.420, FDR-adjusted *P* = 0.00904).

Together, these findings extend the clinical-history associations by linking the NHANES-derived biomarker axes to directly measured abnormalities of myocardial function, arterial stiffness and peripheral vascular status in SG70. The concordant direction of associations across threshold-based and continuous analyses strengthens the physiological evidence for a cardiovascular interpretation of these axes.

### Baseline dietary quality is associated with late-life biological aging and functional capacity

Having linked biological aging to functional capacity, we next examined whether dietary quality assessed at SCHS baseline (1993-1998) was associated with biological age at the SG70 assessment (2021-2025). To place baseline dietary quality in the context of subsequent dietary history, we focused on 515 participants whose changes in DASH scores from baseline and follow-up 3 to SG70 both fell within predefined stability limits (Supplementary Fig. 5). We examined eight baseline dietary indices among participants with relatively stable DASH trajectories, including DASH^14,16,21^, the Planetary Health Diet (PHD)^22^, Comprehensive Dietary Antioxidant Index (CDAI)^23^, alternative Healthy Eating Index-2010 (AHEI-2010)^24^, Vitamin C Equivalent Antioxidant Capacity (VCEAC)^23^, Plant-based Diet Index (PDI)^25^, alternate Mediterranean diet (aMED)^26^ and healthful Plant-based Diet Index (hPDI)^25^. This subset retained a broad range of DASH scores at each assessment, with distributions substantially overlapping those of all participants with available scores (Supplementary Fig. 3).

Smoking exposure is itself represented in the LinAge3 estimate. We therefore examined smoking-related differences separately and restricted dietary-index analyses to never smokers to reduce confounding by smoking exposure. In the stable-DASH subset, current and former smokers had higher ΔLinAge3 than never smokers after multivariable adjustment and Benjamini-Hochberg FDR correction. The estimated differences were 6.12 years for current smokers (95% CI, 3.46 to 8.79 years; FDR-adjusted *P* = 1.58E-05) and 1.69 years for former smokers (95% CI, 0.14 to 3.23 years; FDR-adjusted *P* = 0.0321) (Fig. 7a).

**Fig. 7:**
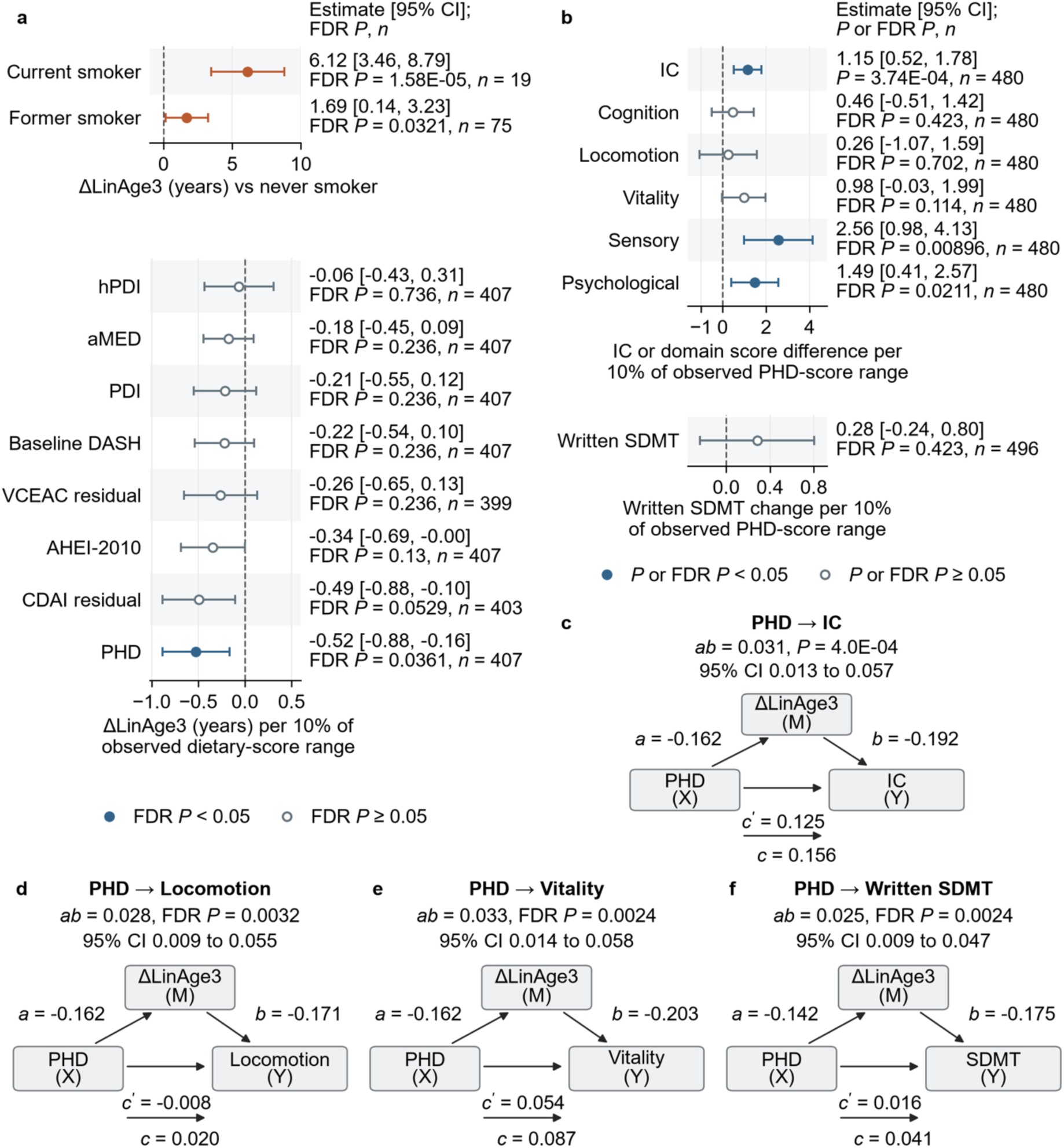
Baseline dietary quality is associated with late-life biological aging and functional capacity. Analyses included participants with relatively stable DASH trajectories. **a,** Smoking contrasts relative to never smokers (*n* = 407; upper plot) and associations of baseline dietary indices with ΔLinAge3 among never smokers (lower plot). **b,** Associations of baseline PHD scores with intrinsic capacity (IC), its five domains and written Symbol Digit Modalities Test (SDMT) performance. IC and domain outcomes use 0-100 scales. Written SDMT uses raw score points. In **a,b,** points and bars represent regression coefficients and 95% confidence intervals (CIs), calculated using conventional ordinary least squares standard errors in **a** and HC3 heteroskedasticity-robust standard errors in **b**. Benjamini-Hochberg FDR correction was applied separately to the two smoking contrasts and eight dietary associations in **a**. In **b**, IC used an unadjusted *P* value; FDR correction covered the six secondary outcomes comprising the five domains and written SDMT. **c-f,** Exploratory path analyses (*n* = 480 in **c-e**; *n* = 496 in **f**). Standardized coefficients represent the PHD-ΔLinAge3 association (*a*), the ΔLinAge3-outcome association conditional on PHD (*b*), and the total (*c*) and remaining (*c′*) PHD-outcome associations. Statistical indirect associations (*ab*) are shown with participant-bootstrap percentile 95% CIs. IC used an unadjusted bootstrap *P* value. A separate FDR correction covered the six secondary indirect-association tests. All models adjusted for age, sex, education level, alcohol consumption and housing type. Analyses in **b-f** included all smoking categories and additionally adjusted for smoking status. Tests were two-sided, and CIs were not adjusted for multiplicity. Arrows specify model structure and do not establish causality. AHEI-2010, alternative Healthy Eating Index-2010; aMED, alternate Mediterranean diet; CDAI, Comprehensive Dietary Antioxidant Index; DASH, Dietary Approaches to Stop Hypertension; hPDI, healthful Plant-based Diet Index; PDI, Plant-based Diet Index; PHD, Planetary Health Diet; VCEAC, Vitamin C Equivalent Antioxidant Capacity; FDR, false discovery rate; X, exposure; M, intermediate variable; Y, outcome.

PHD showed the largest estimated association with lower ΔLinAge3 under the observed-range scaling used: an increment equivalent to 10% of its observed score range was associated with a 0.52-year lower ΔLinAge3 (95% CI, -0.88 to -0.16 years; FDR-adjusted *P* = 0.0361). Residualized CDAI and AHEI-2010 showed nominal associations with lower ΔLinAge3, but neither remained significant after FDR correction (FDR-adjusted *P* = 0.0529 and 0.13, respectively). None of the other dietary indices met the FDR threshold (Fig. 7a).

Given the association between baseline PHD adherence and lower ΔLinAge3, we next examined its relationship with late-life functional capacity among participants with relatively stable DASH trajectories, including never, former and current smokers, with adjustment for smoking status. Higher baseline PHD scores were associated with higher IC, with an increment equivalent to 10% of the observed PHD-score range corresponding to 1.15 points higher IC (95% CI, 0.52 to 1.78; unadjusted *P* = 3.74E-04). Among the six secondary outcomes, associations with sensory function and psychological well-being remained significant after FDR correction. The corresponding estimates were 2.56 points for sensory function (95% CI, 0.98 to 4.13; FDR-adjusted *P* = 0.00896) and 1.49 points for psychological well-being (95% CI, 0.41 to 2.57; FDR-adjusted *P* = 0.0211). Associations with cognition, locomotion, vitality and written SDMT performance did not meet the FDR threshold (Fig. 7b).

We then examined statistical indirect associations of baseline PHD adherence with IC, its five constituent domains and written SDMT performance through ΔLinAge3. For IC, the standardized indirect association was 0.031 (bootstrap 95% CI, 0.013 to 0.057; unadjusted bootstrap *P* = 4.0E-04), corresponding descriptively to approximately 20% of the total estimated association. The PHD-IC coefficient remained positive after inclusion of ΔLinAge3 (standardized β = 0.125; Fig. 7c). Secondary indirect associations remained significant after FDR correction for locomotion (0.028; bootstrap 95% CI, 0.009 to 0.055; FDR-adjusted *P* = 0.0032), vitality (0.033; bootstrap 95% CI, 0.014 to 0.058; FDR-adjusted *P* = 0.0024) and written SDMT performance (0.025; bootstrap 95% CI, 0.009 to 0.047; FDR-adjusted *P* = 0.0024; Fig. 7d-f), although the total-association confidence intervals for these outcomes included zero. Indirect associations for cognition, sensory function and psychological well-being did not meet the FDR threshold (Supplementary Fig. 6).

Together, these findings suggest that a more favorable late-life biological aging profile may statistically account for part of the association between earlier dietary quality and higher IC. The indirect associations through ΔLinAge3 for IC, locomotion, vitality and cognitive processing speed provide specific hypotheses for longitudinal testing.

## Discussion

In this Resource article, we describe SG70, a deeply phenotyped cohort of community-dwelling older Chinese adults nested within the SCHS. SG70 links more than three decades of prospectively collected epidemiological data with comprehensive late-life assessments. Its principal strength is the integration of repeated life-course exposures with functional, physiological, imaging, wearable and biospecimen data from the same individuals. Our exemplar analyses demonstrate the utility of SG70 by establishing cohort-specific IC reference distributions, relating longitudinal dietary patterns to late-life function and identifying interpretable biological aging axes with corresponding biomarker structures across populations.

The IC reference centiles provide a framework for characterizing functional heterogeneity among older Chinese adults in Singapore. Lower IC and wider dispersion at older ages highlight substantial variation in functional capacity among individuals of similar chronological age. Distinct age associations across the constituent domains further emphasize that functional aging cannot be adequately represented by a single performance measure. By positioning individuals within age- and sex-specific reference distributions, IC centiles enable comparisons of relatively higher and lower functional capacity within SG70 and provide a basis for investigating the historical exposures and biological characteristics associated with these differences. With further validation, such distributions could support clinical assessment and the interpretation of functional outcomes in intervention studies^10,11^. Ongoing longitudinal follow-up will help establish whether IC centile position and changes over time predict disability, healthcare needs and other clinically meaningful outcomes. The present curves should therefore be interpreted as reference distributions rather than clinical thresholds or trajectories of within-person decline.

Our analysis of repeated dietary assessments illustrates the value of linking historical exposures to contemporary phenotyping. More recent DASH assessments showed broader associations with IC, and participants with persistently high or low-to-high adherence had higher IC than those with persistently low or high-to-low adherence. These patterns suggest that favorable late-life function can be associated with both sustained and improved dietary adherence. Although these observations do not establish that dietary improvement causes better function, repeated assessments allowed us to distinguish dietary histories that would be indistinguishable from current intake alone. Prospectively collected exposures also reduce reliance on retrospective recall of earlier dietary behavior. This longitudinal context provides a basis for investigating when dietary exposures are most relevant to late-life health, while recognizing that illness and functional limitations may themselves influence subsequent dietary choices.

Clinical and biomarker differences across dietary trajectories linked exposure histories to variation in several physiological systems, motivating examination of coordinated biomarker patterns alongside functional capacity. IC characterizes the physical and mental capacities relevant to independence and quality of life, whereas interpretable biological aging measures organize clinical biomarkers into physiological patterns associated with those capacities. In SG70, integrating routine clinical biomarkers within LinAge3 captured functional variation beyond that explained by chronological age alone.

Associations with gait speed, ABI and cognitive processing speed were observed consistently in both NHANES and SG70 despite differences in ancestry, geography, assessment period and phenotyping protocols, supporting the relevance of these biological aging measures across distinct populations. The processing speed findings were particularly informative because global cognition did not differ significantly between biologically older and biologically younger SG70 participants. Quantitative processing speed measures may therefore capture aspects of cognitive variation associated with biological aging that are not apparent on global screening. Whether these differences precede clinical cognitive impairment requires longitudinal evaluation.

Deconstructing LinAge3 into its constituent PCs connected functional variation with interpretable physiological patterns. After adjustment for chronological age, some PCs showed adverse associations with individual outcomes, whereas others were associated with multiple aspects of function. Among the latter, NHANES PC1M and PC2F aligned with PC1 derived independently in SG70 men and women, respectively, with closer correspondence in women. These axes reflected overlapping CKM-related physiology, consistent with the CKM health framework^27^, with the female axes additionally characterized by prominent iron-related and hematologic variation. The correspondence in biomarker structure and the overlap in clinical associations when the NHANES-derived axes were applied in SG70 suggest that these axes capture shared physiological variation relevant to aging across the two populations.

SG70’s deep phenotyping strengthened the physiological interpretation of these axes by linking them to direct measures of cardiac and vascular function. In men, higher PC1M scores were associated with abnormalities of myocardial function, arterial stiffness and peripheral vascular status. In women, PC2F was associated with arterial stiffness and may also reflect variation in myocardial function. More broadly, the cross-cohort correspondence and convergent physiological associations suggest that some PCs capture reproducible, physiologically informative directions of biomarker covariation, consistent with theoretical work showing that PCs can reflect underlying dynamical modes as systems approach a loss of stability^28,29^.

Comparisons of baseline dietary indices among never smokers with relatively stable DASH trajectories further illustrate the value of SG70’s longitudinal exposure data. Repeated DASH assessments identified participants with relatively stable scores at three timepoints spanning approximately three decades, adding longitudinal context beyond baseline diet alone. Restricting analyses to participants whose DASH-score changes fell within predefined limits allowed baseline dietary quality to be examined in this context, although it did not establish sustained adherence to each dietary pattern represented by the other indices. PHD was the only index whose association with lower ΔLinAge3 remained significant after FDR correction, although differences between indices were not directly tested. This finding connects dietary quality assessed three decades earlier with late-life differences in biological aging metrics and is consistent with evidence linking dietary patterns rich in plant-based foods and whole grains, and lower in ultraprocessed foods, to healthier aging^30^. Together, these analyses demonstrate how SG70 enables investigation of historical dietary exposures in relation to late-life physiological profiles.

Under the fitted linear model, a PHD score increment equivalent to half of its observed range corresponded to approximately 2.6 years lower ΔLinAge3, about 43% of the estimated difference between current and never smokers. This comparison provides context for the magnitude of the association rather than implying equivalent effects of dietary change and smoking cessation. The estimates arose from different contrasts and analytic subsets, and smoking is itself an input to LinAge3.

The association of baseline PHD adherence with late-life IC extends these findings from biological aging metrics to functional capacity. Associations with sensory function and psychological well-being further suggest that historical dietary quality relates to specific dimensions of late-life function. Exploratory path analyses identified statistical indirect associations through ΔLinAge3 for IC, locomotion, vitality and cognitive processing speed. For IC, the indirect estimate represented approximately one-fifth of the total PHD-IC association. Indirect associations were also detected for locomotion, vitality and written SDMT performance despite uncertainty in their total associations with PHD. These findings illustrate how examining biological aging alongside functional capacity can identify relationships not apparent from dietary-functional associations alone. They do not establish causal mediation, however, because ΔLinAge3 and functional outcomes were assessed contemporaneously and may share common determinants^31^. Ongoing follow-up of SG70 participants includes repeat assessments of IC and LinAge3, enabling investigation of whether baseline dietary quality predicts changes in these measures and, with sufficient repeated assessments, whether changes in biological aging metrics precede changes in functional capacity. Deeper biological characterization could help identify candidate physiological processes underlying these relationships.

The present analyses draw on only part of the SG70 resource. Brain MRI, vascular imaging, body composition, wearable-derived physiology and stored biospecimens provide opportunities to investigate how functional heterogeneity relates to organ-specific and molecular variation. SG70 has already supported a study of sleep physiology using continuous wearable monitoring^32^, and ongoing work is examining relationships between life-course diet, brain MRI and cognitive aging^33^. Molecular profiling can extend the clinical biomarker analyses presented here, while electronic health record linkage can connect baseline phenotypes with subsequent disease, healthcare utilization and mortality. Repeat phenotyping will be particularly valuable for distinguishing persistent differences between individuals from within-person changes in biological and functional aging. Together, these capabilities allow hypotheses generated from one set of measurements to be examined using complementary assessments within the same participants.

Several limitations warrant consideration. These observational analyses cannot establish causality and remain susceptible to dietary measurement error and residual confounding. Survival and participation approximately three decades after SCHS recruitment may select for healthier individuals and influence exposure-outcome associations. The cohort’s restricted age range and Chinese ancestry limit generalizability, and its IC centiles are cohort-specific references rather than nationally representative norms. Cross-cohort comparisons also require harmonization of phenotyping protocols and IC measurement and scaling. Biological age and IC were assessed contemporaneously, precluding assessment of their temporal ordering or rates of change. The dietary and exploratory path-analysis findings require independent replication, while longitudinal follow-up is needed to establish the prognostic and clinical value of the biological and functional assessments.

SG70 brings together more than three decades of prospective exposure data, deep late-life phenotyping and comprehensive functional assessment within the same individuals. Our exemplar analyses show how this integration can characterize late-life functional heterogeneity and identify its physiological correlates. Multimodal imaging, wearable-derived physiology and stored biospecimens provide opportunities for deeper biological characterization, while ongoing repeat phenotyping and electronic health record linkage enable investigation of longitudinal changes and their clinical consequences. Together, these capabilities establish SG70 as a platform for investigating how life-course exposures relate to biological and functional aging, and for testing how these measures and their changes over time relate to subsequent clinical outcomes in an underrepresented Asian population.

## Methods

### Study design and participants

#### SG70 cohort

SG70 is a prospective cohort nested within the SCHS, a population-based cohort that enrolled 63,257 Chinese adults aged 45-74 years in Singapore between 1993 and 1998^34^. Repeated SCHS follow-up assessments collected information on lifestyle, medical history, diet and cognitive function, together with biospecimens, providing longitudinal data preceding the SG70 assessment.

Between 2021 and 2025, surviving SCHS participants aged 68-80 years were invited to join SG70. Of 1,500 individuals invited, 1,165 accepted and completed the home-based assessments and 1,111 completed all four center-based visits. All participants provided written informed consent. Participant flow is summarized in Supplementary Fig. 7, and characteristics at SCHS recruitment of the 1,165 SG70 participants are reported in Supplementary Table 8.

Complete data for all five IC domains were available for 1,109 participants (513 men and 596 women), and these were included in the IC reference centile and age-association analyses. Other analyses used samples defined by the availability of the relevant exposures, outcomes and covariates, with sample sizes reported in the corresponding figures and tables.

Participants continue to be followed through linkage with national electronic health records for ascertainment of incident disease, healthcare utilization and mortality. Repeat assessments are ongoing to characterize longitudinal changes in biological and functional aging. The SCHS and SG70 were approved by the Institutional Review Board of the National University of Singapore (NUS-IRB-2020-398) and the Domain Specific Review Board of the National Healthcare Group (2020/01465). This study was reported in accordance with the Strengthening the Reporting of Observational Studies in Epidemiology (STROBE) guidelines for cohort studies^35^.

#### NHANES IV comparison cohort

Selected analyses were replicated using de-identified, publicly available data from the 1999-2002 cycles of the United States National Health and Nutrition Examination Survey (NHANES IV). NHANES was approved by the National Center for Health Statistics Research Ethics Review Board^1^. Linked mortality data were obtained from the National Death Index, with follow-up through December 31, 2019^36^. Analyses used cycles containing the measurements required for LinAge3 and the relevant physical, vascular or cognitive outcomes.

For the cross-cohort functional comparisons, NHANES participants were selected using the observed SG70 chronological age range within each sex, expanded by 0.5 years at each boundary. The resulting inclusion windows were 68.25-81.64 years for men and 68.24-82.26 years for women. This procedure retained 542 NHANES participants (281 men and 261 women; mean age, 74.7 ± 4.0 years). The corresponding SG70 cohort comprised 1,165 participants (543 men and 622 women; mean age 74.9 ± 2.6 years). This selection restricted NHANES to comparable sex-specific age ranges rather than individually matching participants.

### SG70 study procedures

The SG70 assessment protocol comprised three home visits, four center-based visits and continuous wearable monitoring between 2021 and 2025. The linked assessments are illustrated in Fig. 1b, with detailed sample availability reported in Supplementary Table 1.

Home visits included standardized interviewer-administered questionnaires covering sociodemographic characteristics, medical history, medication use, lifestyle behaviors, dietary intake, sleep, oral health, social support, social determinants, quality of life and productive aging. Center-based visits included physical examinations, assessments of the five WHO IC domains, additional physical performance and neurocognitive testing, sensory assessments, cardiovascular and vascular phenotyping, multimodal imaging and biospecimen collection. Cardiovascular assessments included echocardiography, arterial stiffness measurements, vascular ultrasonography and peripheral vascular assessments. Imaging included brain MRI, liver transient elastography, dual-energy x-ray absorptiometry and intraoral scanning.

Wearable monitoring was conducted over 15-28 days using the Oura Ring (Oura Health), capturing free-living measures of sleep, physical activity, heart rate, heart rate variability, respiratory rate and body temperature. Blood, urine, stool, saliva and oral rinse specimens were collected using standardized protocols for clinical testing and long-term biobanking.

### Intrinsic capacity assessment

#### Operationalization of intrinsic capacity

IC was operationalized across the five WHO domains of cognition, locomotion, psychological well-being, sensory function and vitality. Cognition was assessed using the Mini-Mental State Examination (range, 0-30)^37^, locomotion using the Short Physical Performance Battery (range, 0-12)^38^, psychological well-being using the 15-item Geriatric Depression Scale (range, 0-15)^39^, and vitality using seated handgrip strength measured with a Jamar dynamometer^40^. Sensory function incorporated visual acuity expressed as the logarithm of the minimum angle of resolution (logMAR) and pure tone audiometry performed using a Grason-Stadler 18 screening audiometer^41^. IC was calculated only for participants with complete data for all component measures.

Handgrip strength was calculated as the mean of the available hand-specific means, each derived from up to three measurements. When measurements were available for only one hand, that hand’s mean was used. Hearing was scored from 0 to 2 according to the number of ears with a pure tone average ≤ 35 dB across 500, 1,000 and 2,000 Hz. Visual acuity was scored separately for each eye using thresholds adapted from WHO visual impairment categories: 3, no or mild impairment (logMAR ≤ 0.48); 2, moderate impairment (> 0.48 to ≤ 1.00); 1, severe impairment (> 1.00 to ≤ 1.30); and 0, blindness (> 1.30)^42^. Scores were averaged across eyes, and the sensory domain score was calculated as the mean of the hearing and visual acuity scores before scaling.

Complete data for all five IC domains are available for 1,109 participants. Domain scores were transformed to a 0-100 scale using the observed minimum and maximum values in this complete-case sample. Handgrip strength was scaled separately within each sex, whereas the other domains were scaled in the pooled sample. The Geriatric Depression Scale was reverse-coded before scaling. IC was calculated as the unweighted arithmetic mean of the five domain scores.

#### Intrinsic capacity reference centiles

Age-specific IC reference centiles were estimated in 1,109 participants and separately in 513 men and 596 women using the lambda-mu-sigma approach and its extensions within the generalized additive models for location, scale and shape framework^9,43,44^. For centile modeling, chronological age was calculated as the interval between date of birth and the first SG70 visit, divided by 365.25 days, and rounded to the nearest year. Models were fitted using the lms() function in the R package gamlss^45^ with trans.x = TRUE. For each analysis, the age-transformation power was estimated using an initial normal model with a smooth term for age in the location parameter and a constant scale parameter. The power was selected by minimizing the generalized Akaike information criterion (GAIC) with a penalty of 3 per effective degree of freedom. The estimated power was 1.49994 in all three analyses, near the upper limit of the 0-1.5 search interval.

After age transformation, the Box-Cox Cole and Green (BCCGo), Box-Cox power exponential (BCPEo) and Box-Cox *t* (BCTo) distributions were compared using the same GAIC penalty of 3. The selected distribution was BCPEo for the pooled cohort and BCCGo for both sex-specific analyses^46^. Location, scale and skewness parameters were modeled using penalized B-splines of transformed age. In the pooled BCPEo model, kurtosis was also modeled using a penalized B-spline of transformed age. Smoothing parameters were estimated by local maximum likelihood. Model diagnostics included residual plots and worm plots. Models were fitted over the full available age range in each analysis, and the 3rd to 97th centiles are shown for ages 70-80 years.

#### Associations between intrinsic capacity and chronological age

Associations of chronological age with IC and its constituent domains were evaluated in all 1,109 participants and separately in men and women using Spearman rank correlation coefficients. Chronological age was analyzed without rounding. Two-sided *P* values were obtained using the cor.test function in R. Relationships were visualized using locally estimated scatterplot smoothing curves with a span of 0.7 and 95% confidence intervals.

### Dietary assessment

Dietary intake over the preceding year was assessed at SCHS baseline (1993-1998) using a locally validated, semiquantitative 165-item food frequency questionnaire^34^. At follow-up 3 (2014-2016) and the SG70 assessment (2021-2025), dietary intake over the preceding year was assessed using an interviewer-administered 21-item food and beverage screening questionnaire previously described in SCHS publications^16,21^.

Dietary quality across the three assessments was characterized using a modified seven-component Dietary Approaches to Stop Hypertension (DASH) score^14,16,21^. Components comprised fruit, vegetables, whole grains, nuts and legumes, total dairy products, red and processed meat, and sugar-sweetened beverages. Compared with the original score, total dairy replaced low-fat dairy, and sodium was omitted because the dietary screener did not adequately capture sodium intake^21^. Component-specific quintile cutoffs were derived separately at each assessment using the corresponding intake distributions among SG70 participants. Each component was scored from 1 to 5, with higher scores assigned to higher intakes of the first five components and lower intakes of the remaining two. Component scores were summed to yield a total of 7-35, with higher scores indicating greater adherence. Scores therefore characterized relative dietary adherence within the cohort at each assessment.

Additional analyses used dietary index scores derived previously for each SG70 subject at SCHS baseline, including the alternative Healthy Eating Index-2010 (AHEI-2010)^24^, alternate Mediterranean diet (aMED)^26^, Plant-based Diet Index (PDI)^25^, healthful Plant-based Diet Index (hPDI)^25^, Planetary Health Diet (PHD)^22^, Comprehensive Dietary Antioxidant Index (CDAI)^23^ and Vitamin C Equivalent Antioxidant Capacity (VCEAC)^23^. Cohort-specific scoring methods have been described previously^16,22,23,47^.

### DASH scores, dietary trajectories and intrinsic capacity

Associations of DASH scores at baseline, follow-up 3 and the SG70 assessment with IC and its five constituent domains were evaluated using separate multivariable linear regression models. DASH scores and outcomes were standardized before model fitting. Models were adjusted for age at the corresponding dietary assessment, sex, education level, smoking status, alcohol consumption and housing type, the latter serving as a proxy for socioeconomic position. Benjamini-Hochberg FDR correction^48^ was applied across the 18 associations comprising three dietary assessments and six outcomes.

Longitudinal dietary trajectories were defined using assessment-specific DASH score tertiles. At baseline and follow-up 3, the lowest and highest tertiles corresponded to scores ≤ 19 and ≥ 23, respectively; the corresponding thresholds at SG70 were ≤ 20 and ≥ 24. Participants in the highest or lowest tertile at all three assessments were classified as having persistently high or persistently low DASH adherence, respectively. Participants whose SG70 tertile was at least one tertile higher or lower than their baseline tertile were classified as having low-to-high or high-to-low DASH adherence, respectively. All remaining participants were classified as having “other” DASH trajectories. Comparisons were restricted to the four persistent or directionally changing groups, excluding the “other” category.

Differences in IC across these four groups were evaluated using ordinary least squares regression, with raw IC as the outcome and adjustment for current age, sex, smoking status, education level, alcohol consumption and housing type. Analyses included 714 participants from the four trajectory groups with complete data for IC and all model covariates. Trajectory group and categorical covariates were entered as factors, with persistently low DASH adherence, male sex and residence in a one- or two-room Housing and Development Board flat serving as the reference categories for trajectory group, sex and housing type, respectively. No group-by-covariate interactions were included. The overall trajectory group effect was evaluated using a Type II *F*-test. Six pairwise differences were estimated as linear contrasts from the fitted model, with 95% confidence intervals and two-sided *t*-test *P* values. Reported pairwise *P* values were not adjusted for multiple comparisons.

Marginal adjusted group means were calculated by assigning each participant to each trajectory group in turn, retaining their observed covariates and averaging the resulting model predictions across the complete-case sample. Participant-level covariate-adjusted IC values were displayed as notched box plots. Notches represented approximate confidence intervals around the medians, whereas the omnibus test evaluated differences in covariate-adjusted group means.

### Clinical and laboratory measures across dietary trajectories

We evaluated 61 clinical and laboratory measures across the four principal DASH trajectory groups, comprising the complete set of LinAge3 input variables and three additional lipid measures not included in LinAge3: total cholesterol, triglycerides and high-density lipoprotein cholesterol. For each measure, analyses included participants with complete data for that measure, trajectory group, age and sex. Values were standardized to z-scores within the measure-specific analytic sample.

Each measure was analyzed using an ordinary least squares model including trajectory group, age and sex. The overall trajectory group effect was evaluated using an omnibus *F*-test comparing this model with a reduced model containing age and sex only. Benjamini-Hochberg FDR correction was applied across all 61 tests. Measures with FDR-adjusted *P* < 0.05 were displayed in the heatmap, with colors representing observed group mean z-scores rather than covariate-adjusted estimates. Statistical results for all screened measures are reported in Supplementary Table 3.

Questionnaire-derived measures included a smoking status score, a comorbidity index and a self-health index. In SG70, smoking status was scored from reported cigarette consumption as 0, 1, 2 or 3 for 0, 1-5, 6-9 or ≥ 10 cigarettes per day, respectively. The comorbidity and self-health indices were constructed as previously described^12^.

### LinAge3 biological age estimation

Biological age was estimated using LinAge3, an interpretable principal component (PC)-based clinical aging clock adapted from LinAge2^13^. The healthcare utilization index included in LinAge2 was omitted from LinAge3 because it was unavailable in SG70 and its interpretation depends on the healthcare system. The model was retrained using NHANES IV 1999-2000 data and evaluated in NHANES IV 2001-2002 data using the procedure previously published^12,13^. The resulting LinAge3 model was then applied to all 1,165 SG70 participants. Incomplete biomarker profiles were handled using probabilistic principal component analysis to estimate latent PC scores from available biomarker measurements^49^. ΔLinAge3 was calculated as biological age minus chronological age, with positive and negative values indicating biological ages above and below chronological age, respectively.

### Mortality rate doubling time and biological age groups

A population-specific MRDT was estimated using age-specific death rates for Singapore residents in 2025 obtained from the Singapore Department of Statistics^20^. Five-year age groups from 40-44 to 85-89 years were represented by their midpoint ages. Under a Gompertz model, the natural logarithm of the mortality rate was regressed on age using ordinary least squares:

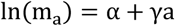

where m_a_ denotes the mortality rate at age a and γ denotes the age-related increase in log mortality. The fitted mortality slope was γ = 0.102 year^−1^ (95% CI 0.099 to 0.106; R^2^ = 0.998), corresponding to an estimated MRDT of:

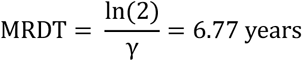

For use as a statistical cutoff, the estimated MRDT was rounded to 7 years to define meaningfully biologically younger (ΔLinAge3 ≤ -7 years) and meaningfully biologically older (ΔLinAge3 ≥ +7 years) groups. These thresholds were anchored to approximately one population MRDT. Under the fitted Singapore Gompertz model, a seven-year age difference corresponds to an approximately twofold difference in all-cause mortality rate.

### Cross-cohort comparisons and age-normalized functional outcomes

SG70 gait speed was calculated as 4 meters divided by the mean completion time across two fast-walking trials. NHANES gait speed was calculated as 6.096 meters divided by the available 20-foot walk time. SG70 knee peak force was calculated as the mean of the right and left measurements in kilograms and converted to newtons by multiplying by 9.81; NHANES knee peak force was obtained from the corresponding measurement in newtons. Worst ABI was defined as the lower of the left and right measurements. Sex-stratified density plots were generated using participants with available data for each measure.

Age-normalized outcomes included gait speed, knee peak force and ABI in both cohorts; IC, its five constituent domains and written SDMT performance in SG70^50^; and DSST performance in NHANES^1^. For each outcome, age-expected values were estimated using a cohort-specific linear regression model with chronological age as the predictor. Models were fitted using participants with available outcome and age data, without restriction to the extreme ΔLinAge3 groups.

Age-normalized values were calculated as observed-to-expected ratios, with values above or below 1 indicating higher or lower values than expected, respectively, based on the linear models for chronological age. Ratios were compared between biologically younger and biologically older participants within each cohort using sex-adjusted linear regression models.

### Principal component associations and cross-cohort correspondence

SG70 biomarker profiles were transformed using the fixed NHANES-derived LinAge3 preprocessing and reference normalization and scored against the original sex-specific NHANES PC loading vectors. For incomplete profiles, PC scores were estimated using the fitted probabilistic scoring model. Neither the preprocessing parameters nor the PC loadings were re-estimated in SG70 for these outcome analyses. An independently fitted SG70 principal component analysis was used solely to evaluate cross-cohort cosine similarity and correspondence of biomarker loading patterns (see below).

Associations of retained clock PCs with IC, its five domains and written SDMT performance were evaluated using separate ordinary least squares linear regression models within each sex, with one PC score and chronological age as predictors. PC scores, chronological age and functional outcomes were standardized to z-scores. All seven functional outcomes were entered with their signs reversed, so that positive coefficients indicated poorer function with increasing PC score. Each analysis included participants with complete data for the outcome, PC score and chronological age.

Two-sided *P* values were obtained from *t*-tests of the PC coefficients. Benjamini-Hochberg FDR correction was applied separately across 70 associations in men (10 PCs and seven outcomes) and 98 associations in women (14 PCs and seven outcomes), including both positive and negative coefficients. Only positive coefficients with FDR-adjusted *P* < 0.05 were displayed in Fig. 5a.

For the independent analysis in Fig. 5b, principal component analysis was performed separately in SG70 men and women using all 58 LinAge3 inputs. Inputs were transformed according to the LinAge3 log-transformation rules. Except for the comorbidity index, self-health index, smoking status score and absolute basophil count, inputs were standardized using the mean and population standard deviation of the available measurements within each SG70 sex group, and standardized values were capped at -6 and +6. Of the 1,165 SG70 participants, 925 (79.4%) had complete data for all 58 inputs (458 of 543 men and 467 of 622 women). Within each sex, the complete-case matrix was centered column-wise and PC loadings were estimated by full singular value decomposition.

Cross-cohort correspondence was assessed by comparing the loading vectors of NHANES PC1M and SG70-derived male PC1, and of NHANES PC2F and SG70-derived female PC1. Cosine similarity was calculated across all 58 inputs in the same order. Each SG70 loading vector was aligned in sign with its NHANES counterpart, and absolute cosine similarities were reported descriptively. To contextualize the observed cross-cohort alignment, we calculated the probability that a uniformly random unit vector in 58-dimensional space would achieve an equal or greater absolute cosine similarity with any of 58 orthogonal PC axes, using the isotropic random-orientation model^51^.

### Biomarker network construction

Loading-based networks were constructed for each pair of corresponding NHANES and SG70 PCs. Within each sex, 56 clinical inputs (excluding the questionnaire-derived comorbidity and self-health indices) were ranked by their loadings on the corresponding NHANES PC. The eight biomarkers with the largest positive loadings and the eight with the most negative loadings were displayed in both cohort networks. Node size and color represented the magnitude and sign of each biomarker’s cohort-specific loading.

For each biomarker pair, the edge value was the product of its two loadings within the cohort. A common set of edges was selected for each sex using the larger absolute loading product across the two cohorts. Pairs above the 65th percentile of these values were retained, with a minimum of 12 and an initial maximum of 28 edges. Edges from a maximum spanning tree were then added as needed to preserve connectivity. Edge width and line style represented the magnitude and sign of the cohort-specific loading product. The same node positions were used for the two cohort networks within each sex.

### Clinical associations

In both cohorts, associations with clinical conditions and self-rated health were evaluated using NHANES-derived PC1M in men and PC2F in women. Participants were drawn from the NHANES 1999-2002 cycles and SG70. PC scores were standardized within each cohort and sex. Models were adjusted for chronological age and included participants with available data for the outcome, PC score and chronological age.

Binary clinical outcomes were ascertained from NHANES health questionnaires and SG70 medical history questionnaires and analyzed using logistic regression. Self-rated health was analyzed using linear regression. Valid NHANES self-rated health responses ranged from 1 to 5, with responses coded 7 or 9 treated as missing. SG70 self-rated health was reverse-coded as 100 minus the reported score, so that higher values indicated poorer health in both cohorts. Self-rated health scores were standardized before analysis.

Per 1-standard-deviation increase in PC score, logistic regression coefficients represented log odds ratios for clinical conditions and linear regression coefficients represented differences in self-rated health expressed in standard deviation units. Benjamini-Hochberg FDR correction was applied across all estimable outcomes separately within each cohort and sex. Only positive coefficients with nominal *P* < 0.05 are displayed.

### Cause-specific mortality associations

Cause-specific mortality associations were evaluated in NHANES using National Center for Health Statistics linked mortality files, based on linkage to the National Death Index, with follow-up through December 31, 2019^36^. Participants whose ages were top-coded at 85 years and those who died from accidents were excluded during preparation of the analysis dataset. Follow-up time was calculated from the examination date using the recorded follow-up duration in months divided by 12.

Age-adjusted cause-specific Cox proportional hazards models were fitted separately by sex and cause of death for the 0-5-year and 10-20-year follow-up windows. Analyses used NHANES male PC1 and female PC2, with PC scores standardized within sex and baseline chronological age entered as a continuous covariate. For the 0-5-year analyses, follow-up began at examination and was administratively censored at year 5. The 10-20-year analyses included participants with observed follow-up beyond year 10, with delayed entry at year 10 and administrative censoring at year 20. Participants followed beyond the end of either window were retained and censored at the corresponding boundary. For each cause-specific analysis, deaths from the specified cause were counted as events, whereas deaths from other causes ended follow-up without being counted as events. Participants without a recorded death were censored at the earlier of their last recorded follow-up and the end of the analysis window.

Analyses required complete data for PC score, baseline age, follow-up duration and mortality outcome. The 0-5-year analyses included 3,800 men and 4,084 women, and the 10-20-year analyses included 3,307 men and 3,752 women. Models were fitted only for outcomes with at least nine deaths from the specified cause. Hazard ratios and 95% confidence intervals were estimated per 1-standard-deviation increase in PC score, with two-sided Wald tests used to assess associations. Benjamini-Hochberg FDR correction was applied separately across all estimable PC-mortality associations within each sex-by-window panel, before filtering for visualization. Heatmaps displayed positive log hazard ratios with nominal *P* < 0.05.

### Cardiac and vascular associations in SG70

Associations of NHANES PC1M in men and PC2F in women with cardiac and vascular abnormalities were evaluated separately within each sex. Each outcome analysis included participants with available data for the corresponding cardiovascular measurement, PC score and chronological age.

Impaired GLS was defined as > −16%, indicating less negative strain^52^. High cfPWV was defined as ≥ 10 m/s^53^. CAVI was summarized as the mean of the right and left measurements, with values ≥ 9 classified as high^54^. Low ABI was defined as ≤ 0.90 in either leg^55^.

Separate logistic regression models were fitted for each outcome within each sex, including PC score and chronological age as predictors. Associations were expressed as odds ratios per 1-standard-deviation increase in PC score, with Wald 95% confidence intervals and two-sided Wald *P* values.

Benjamini-Hochberg FDR correction was applied across the eight associations comprising four outcomes in each sex, with FDR-adjusted *P* < 0.05 considered statistically significant. For descriptive visualization, observed percentages of participants with each abnormality were plotted across sex-specific PC-score quintiles with Wilson 95% confidence intervals. Confidence intervals were not adjusted for multiplicity.

To assess whether the associations depended on the thresholds used to define cardiovascular abnormalities, GLS, cfPWV, bilateral mean CAVI and ABI were also analyzed as continuous outcomes. Separate ordinary least squares regression models were fitted for each outcome within each sex, with PC score and chronological age as predictors. Coefficients and 95% confidence intervals were reported in the original outcome units per 1-standard-deviation increase in PC score. Benjamini-Hochberg FDR correction was applied across the eight continuous-outcome associations, separately from the threshold-based analyses.

### Dietary indices and smoking in relation to biological aging

A stable dietary-pattern subset was defined among participants with DASH scores available at baseline, follow-up 3 and the SG70 assessment. Two change measures were calculated: SG70 minus baseline DASH and SG70 minus follow-up 3 DASH. Participants were retained in the stable-DASH category if the absolute value of each change did not exceed one standard deviation of its corresponding cohort-wide change distribution, with both intervals centered on zero.

Associations between baseline dietary indices and ΔLinAge3 were evaluated among never smokers in this subset using separate ordinary least squares linear regression models. The eight indices were DASH, PHD, CDAI, AHEI-2010, VCEAC, PDI, aMED and hPDI. CDAI and VCEAC were analyzed using residualized scores derived as previously described^23^. Models adjusted for age, sex, education level, alcohol consumption and housing type, with education, alcohol consumption and housing type entered as categorical variables. Each analysis included participants with complete data for the dietary score, outcome and covariates.

Each dietary score was independently rescaled to 0-100 using its observed minimum and maximum in the corresponding stable-DASH never-smoker analysis sample, calculated as 100 × (score − minimum)/(maximum − minimum). CDAI and VCEAC were analyzed on their residualized scales, with VCEAC residual values above the sample mean plus six standard deviations excluded before rescaling. Regression coefficients and 95% confidence intervals were expressed as differences in ΔLinAge3, in years, per 10-percentage-point increase in the rescaled score, equivalent to 10% of the observed dietary-score range.

Smoking associations were evaluated within the stable-DASH subset using an ordinary least squares linear regression model with smoking status as a categorical predictor and never smokers as the reference group, adjusted for the same covariates. Estimates represented differences in ΔLinAge3 for former and current smokers relative to never smokers. Confidence intervals were calculated using conventional ordinary least squares standard errors and were not adjusted for multiplicity. All tests were two-sided. Benjamini-Hochberg FDR correction was applied separately across the eight dietary associations and the two smoking contrasts, with FDR-adjusted *P* < 0.05 considered statistically significant.

### Baseline Planetary Health Diet adherence and functional capacity

Associations of baseline PHD scores with IC, its five constituent domains and written SDMT performance were evaluated in the stable-DASH subset defined above, including never, former and current smokers. Separate ordinary least squares models were fitted for each outcome, adjusting for age, sex, education level, smoking status, alcohol consumption and housing type. Each analysis included participants with complete data for PHD, the outcome and all covariates.

PHD scores and outcomes were standardized within each model-specific analysis sample. Coefficients were expressed as differences in original outcome units per increment equivalent to 10% of the observed PHD-score range, calculated as the maximum minus the minimum within that sample. Confidence intervals and two-sided *P* values were calculated using HC3 heteroskedasticity-robust standard errors^56^. IC was evaluated separately using an unadjusted *P* < 0.05 threshold. Benjamini-Hochberg FDR correction was applied across the six secondary associations comprising the five IC domains and written SDMT performance, with FDR-adjusted *P* < 0.05 considered statistically significant. Confidence intervals were not adjusted for multiplicity.

### Exploratory statistical indirect associations

Exploratory path analyses were conducted for IC, its five constituent domains and written SDMT performance among participants across all smoking categories within the stable-DASH subset. Baseline PHD was specified as the exposure, ΔLinAge3 as the intermediate variable and each functional measure as the outcome. Each analysis included participants with complete data for the exposure, intermediate variable, outcome and covariates.

Separate linear models estimated the association of PHD with ΔLinAge3 (path *a*), the association of ΔLinAge3 with the outcome conditional on PHD (path *b*), and the total association of PHD with the outcome before inclusion of ΔLinAge3 (path *c*) and the remaining association after its inclusion (path *c′*). All models were adjusted for age, sex, education level, smoking status, alcohol consumption and housing type. Path coefficients were expressed on standardized scales, with HC3 heteroskedasticity-robust standard errors used for inference on individual coefficients. Within each outcome, all path models used identical complete-case participants, covariates and variable scaling.

Statistical indirect associations were calculated as the product *ab*. Percentile 95% confidence intervals were estimated using 5,000 participant-level bootstrap resamples^57^. Both constituent regressions and the total-association model were refitted within each resample using the same resampled participants. Standardization was based on the original outcome-specific complete-case sample and was held fixed across resamples. Two-sided bootstrap *P* values were calculated by adding one to the smaller of the counts of indirect estimates at or below zero and at or above zero, dividing by 5,001, and multiplying by two; values were capped at 1. The IC indirect association was evaluated using an unadjusted bootstrap *P* value. Benjamini-Hochberg FDR correction was applied across the six secondary indirect-association tests comprising the five IC domains and written SDMT performance. Statistical significance was defined as an unadjusted *P* < 0.05 for IC and an FDR-adjusted *P* < 0.05 for secondary outcomes. Confidence intervals were not adjusted for multiplicity. For IC, the ratio *ab/c* was reported descriptively to express the indirect association relative to the total association.

### Statistics and reproducibility

Analyses used available data for the variables required by each model, resulting in analysis-specific sample sizes. Missing biomarker data for LinAge3 estimation were handled using the probabilistic principal component framework described above. Covariate adjustment and multiple-testing procedures were specified separately for each analysis.

Tests of individual regression coefficients and correlations were two-sided. Unless otherwise specified, nominal *P* < 0.05 was considered statistically significant; analyses incorporating Benjamini-Hochberg correction used FDR-adjusted *P* < 0.05. Statistical analyses were performed using R version 4.4.1 and Python version 3.12.13.

## Data Availability

Requests for access to the SG70 dataset should be directed to the corresponding authors and may be considered for bona fide research through collaboration with the study investigators, subject to institutional approval, data-sharing agreements and applicable ethical and regulatory requirements. NHANES survey data for the 1999-2000 and 2001-2002 cycles are publicly available from the National Center for Health Statistics (https://wwwn.cdc.gov/nchs/nhanes/Default.aspx). The public-use linked mortality files with follow-up through 2019 are available from the same source (https://ftp.cdc.gov/pub/Health_Statistics/NCHS/datalinkage/linked_mortality/). Age-specific death rates for Singapore residents in 2025 are publicly available from the Singapore Department of Statistics (https://tablebuilder.singstat.gov.sg/table/TS/M810141).

https://ftp.cdc.gov/pub/Health_Statistics/NCHS/datalinkage/linked_mortality/

https://tablebuilder.singstat.gov.sg/table/TS/M810141

## Data availability

Requests for access to the SG70 dataset should be directed to the corresponding authors and may be considered for bona fide research through collaboration with the study investigators, subject to institutional approval, data-sharing agreements and applicable ethical and regulatory requirements. NHANES data and public-use linked mortality files are publicly available from the National Center for Health Statistics^1,36^. Age-specific death rates for Singapore residents in 2025 are publicly available from the Singapore Department of Statistics^20^.

## Code availability

Custom scripts used for data processing, statistical analyses and figure generation are available from the corresponding authors upon reasonable request. The LinAge3 implementation used in this study is proprietary software provided by the National University of Singapore. The source code and trained model parameters are not available for distribution. To facilitate independent verification, researchers may request access to the fixed software version used in this study through a secure hosted interface. This interface allows researchers to calculate LinAge3 for user-supplied biomarker profiles, including incomplete profiles. Access is accompanied by methodological documentation and example inputs and outputs, and is subject to reasonable conditions protecting intellectual property. Requests for access should be directed to J.G.

## Acknowledgements

We thank Ms. Siew-Hong Low of the National University of Singapore (NUS) for supervising fieldwork for the SCHS and SG70. SG70 was supported by the National Medical Research Council, Singapore (CSA-SI, MOH-000434; MOH-002038-00; CSASI25jul-0003), and the Yong Loo Lin School of Medicine, NUS. The SCHS was supported by US National Cancer Institute (grant nos. R01CA144034 and UM1CA182876) and the Singapore Ministry of Health’s National Medical Research Council through its Strategic Cohorts Funding scheme (project no. P2022-02). This research was also supported by the NUS Academic Health Programme Fund (FY25 AHP/04/Ageing/01), awarded to S.F. and J.G. S.F. is additionally supported by the Academic Fellowship Scheme of the NUS Medicine Clinician Scientist Development Unit and the National University Health System Clinician Scientist Programme (NCSP 3.0). J.Z. (202506160116) and H.Y. (202506160117) were supported by the China Scholarship Council. J.Z. was further supported by the Fundamental Research Funds for the Central Universities (Huazhong University of Science and Technology, grant no. 2025JYCXJJ014).

## Author contributions

S.F., J.G. and W.-P.K. conceived and designed the study. S.F., A.A.N., D.D.L., Y.E.C., K.A.D., J.Z., H.Y. and J.G. analyzed and interpreted the data. B.Y.L.G. and L.H.L. collected, preprocessed and managed the data. Y.S.C. provided strategic guidance and institutional support. S.F. and J.G. drafted the manuscript. S.F., J.G. and W.-P.K. revised and finalized the manuscript.

