## Supplementary Information for "SG70: a deeply phenotyped Asian aging resource integrating life-course epidemiology, biological aging and intrinsic capacity"

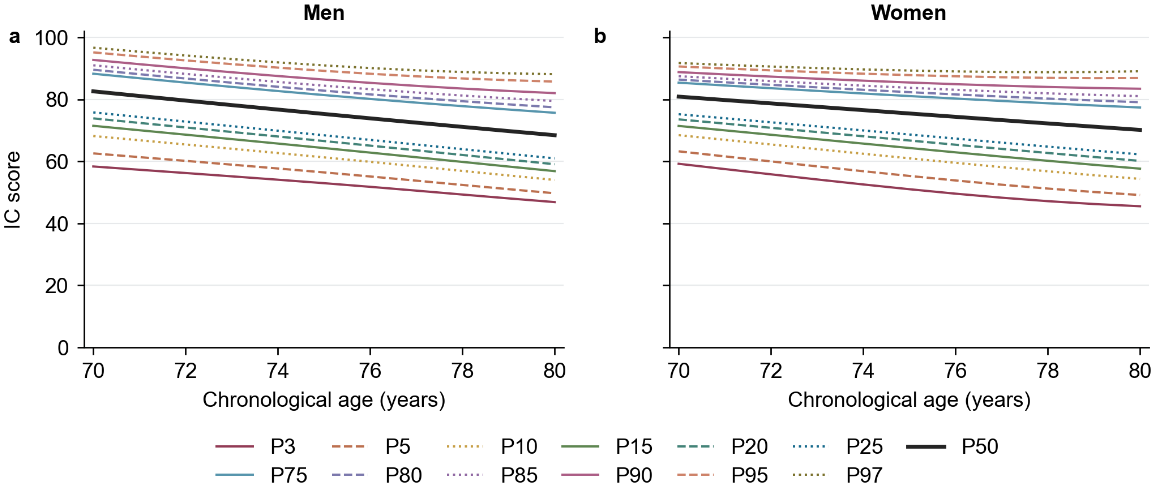


**Supplementary Fig. 1: Sex-specific intrinsic capacity (IC) reference centiles in SG70.** Age-specific IC centiles for men (**a**; $n = 513$) and women (**b**; $n = 596$), estimated using generalized additive models for location, scale and shape. Models were fitted using the full available age range within each sex. Curves spanning the 3rd to 97th centiles are shown for ages 70-80 years.

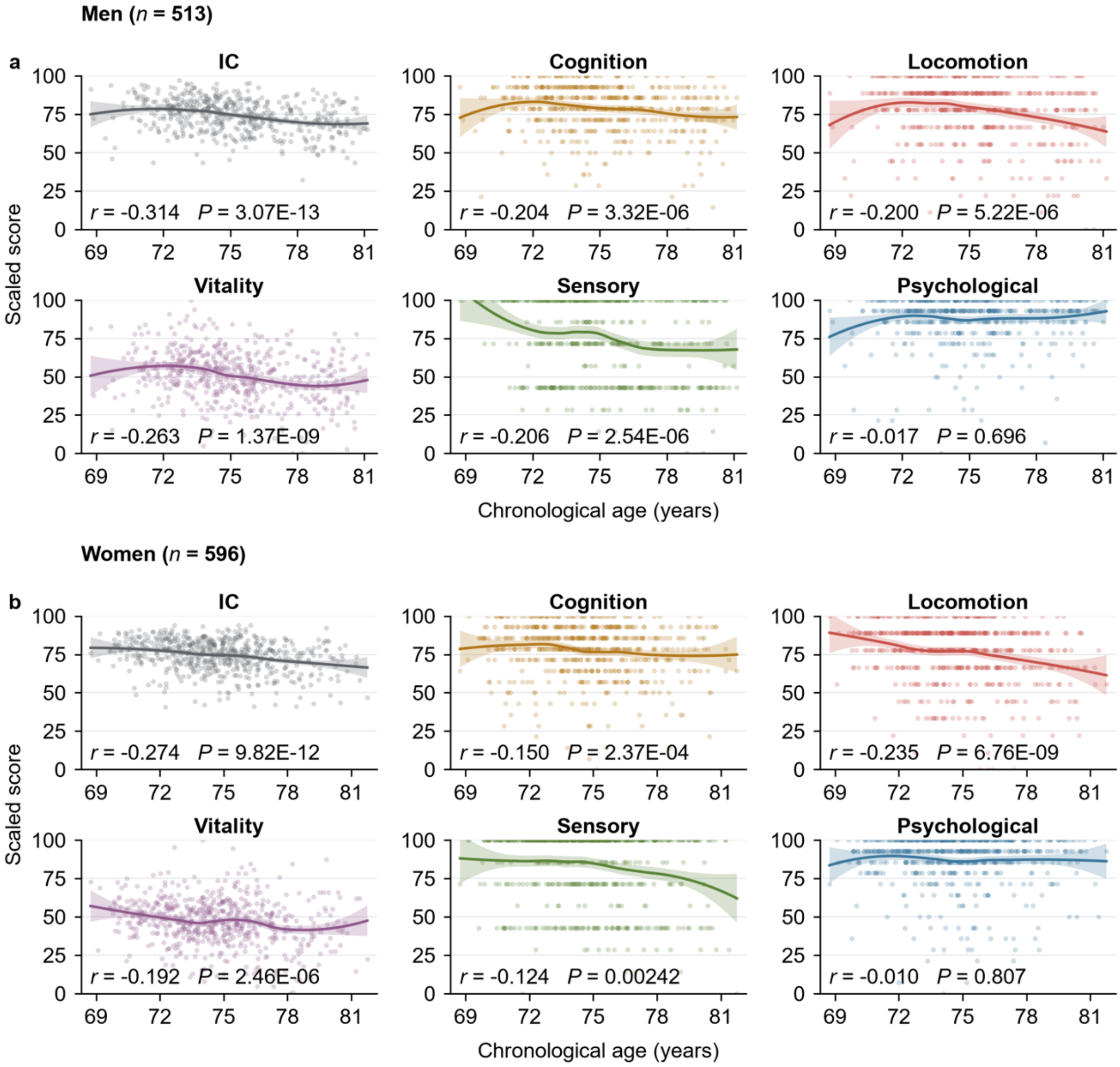


**Supplementary Fig. 2: Associations of chronological age with intrinsic capacity (IC) and its constituent domains by sex.** Associations are shown for men (**a**) and women (**b**) with complete IC domain data, without restriction to ages 70-80 years. Points represent individual participants. Lines show locally estimated scatterplot smoothing fits with shaded 95% confidence intervals. Spearman correlation coefficients and two-sided $P$ values are shown.

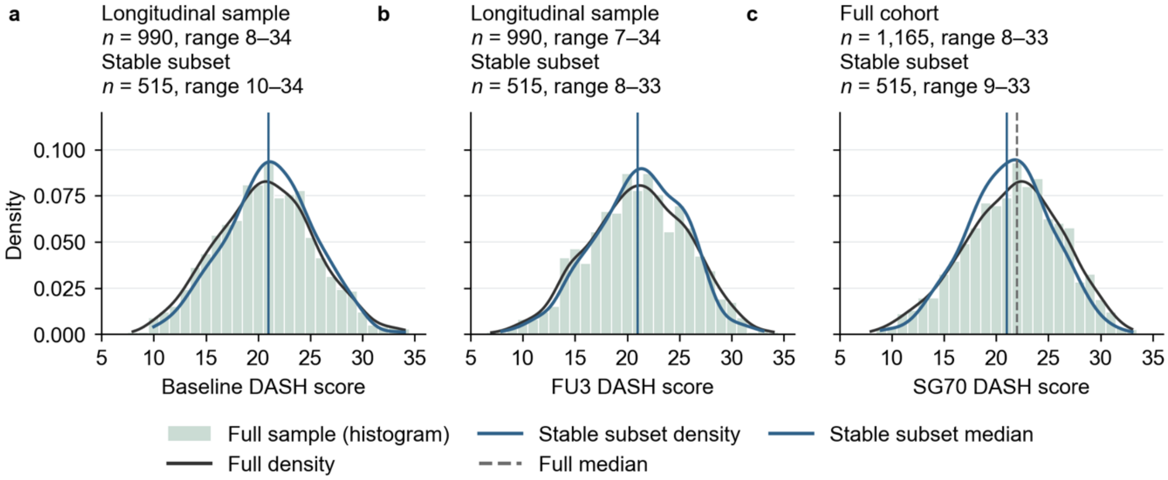


**Supplementary Fig. 3: Distributions of Dietary Approaches to Stop Hypertension (DASH) scores across three dietary assessments.** Distributions are shown at Singapore Chinese Health Study baseline (1993-1998; **a**), follow-up 3 (FU3; 2014-2016; **b**) and SG70 (2021-2025; **c**). Baseline and FU3 distributions include participants with scores at all three assessments. The SG70 distribution includes the full cohort. Density-normalized histograms use common one-point bins. Curves show kernel density estimates for each panel’s full sample and the stable-DASH subset; vertical lines mark their medians, as keyed.

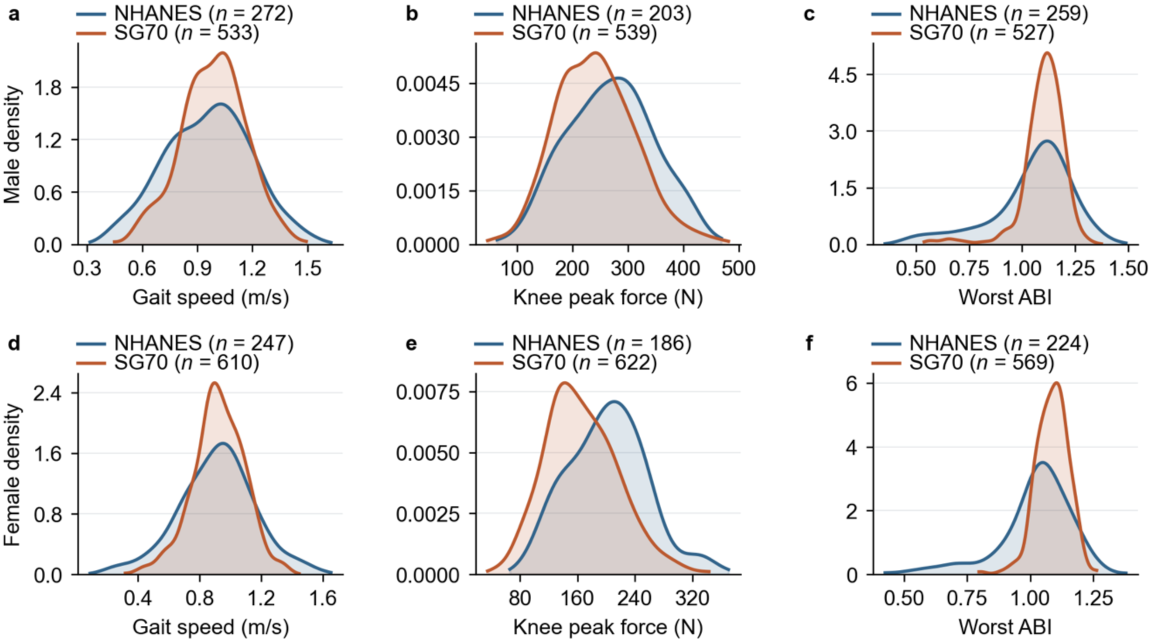


**Supplementary Fig. 4: Distributions of physical and vascular function measures in NHANES IV and SG70.** Density plots compare gait speed, knee peak force and worst ankle-brachial index (ABI) in men (**a-c**) and women (**d-f**). NHANES IV participants were selected using sex-specific age-range restrictions based on SG70. Panel-specific sample sizes reflect available measurements. Gait speed was derived from a 20-foot walk in NHANES IV and a fast 4-meter walk in SG70. Worst ABI is the lower of the left and right measurements. m/s, meter per second; N, newtons.

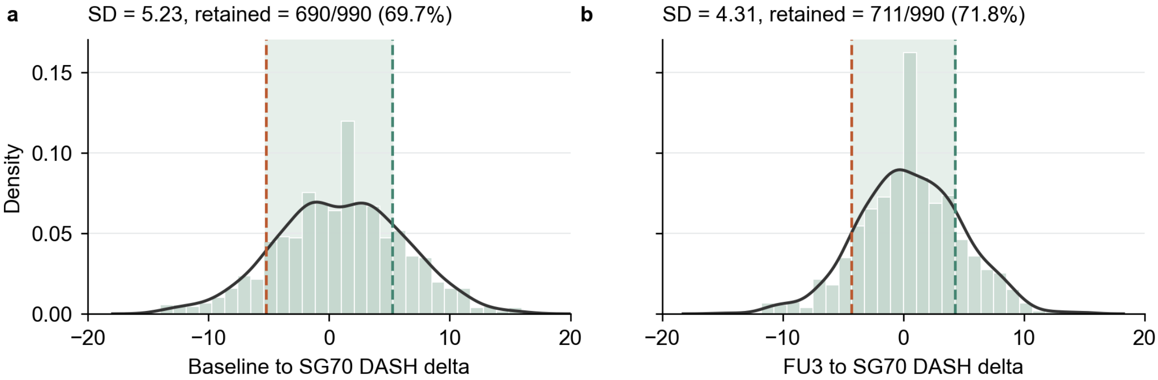


**Supplementary Fig. 5: Identification of participants with relatively stable Dietary Approaches to Stop Hypertension (DASH) trajectories.** Distributions show SG70 minus baseline (**a**) and SG70 minus follow-up 3 (FU3; **b**) DASH scores. Histograms are density-normalized. Black curves show smoothed density estimates. Shading and dashed lines mark intervals within one standard deviation (SD) of zero. Retained counts refer to each criterion separately. Participants meeting both criteria formed the stable-DASH subset ($n$ = 515).

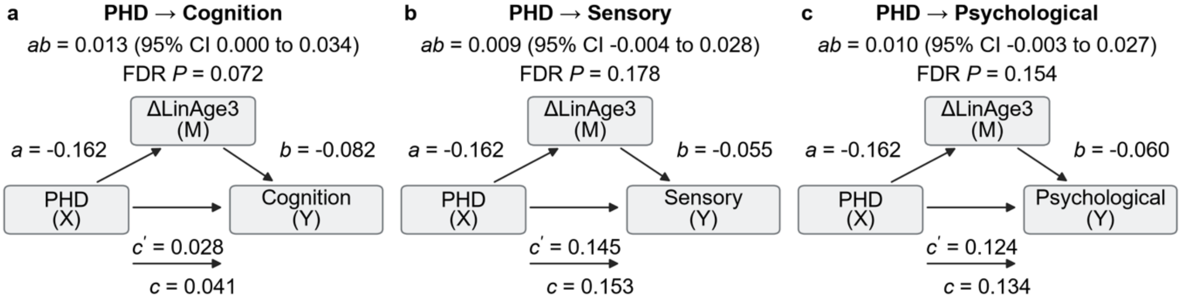


**Supplementary Fig. 6: Exploratory statistical indirect associations of baseline Planetary Health Diet (PHD) adherence with intrinsic capacity (IC) domains through ΔLinAge3.** Path analyses for cognition (**a**), sensory function (**b**) and psychological well-being (**c**) included all smoking categories within the stable-DASH subset ($n = 480$ each). Standardized coefficients represent PHD-ΔLinAge3 ($a$), ΔLinAge3-outcome conditional on PHD ($b$), and total ($c$) and remaining ($c'$) PHD-outcome associations. Statistical indirect associations ($ab$) are shown with participant-bootstrap percentile 95% confidence intervals (CIs). Models adjusted for age, sex, education level, smoking status, alcohol consumption and housing type. Benjamini-Hochberg FDR correction covered six secondary indirect-association tests – the five IC domains and written Symbol Digit Modalities Test – including those in Fig. 7. FDR-adjusted $P < 0.05$ indicated significance. CIs were not adjusted for multiplicity. Arrows specify model structure and do not establish causality. DASH, Dietary Approaches to Stop Hypertension; FDR, false discovery rate; X, exposure; M, intermediate variable; Y, outcome.

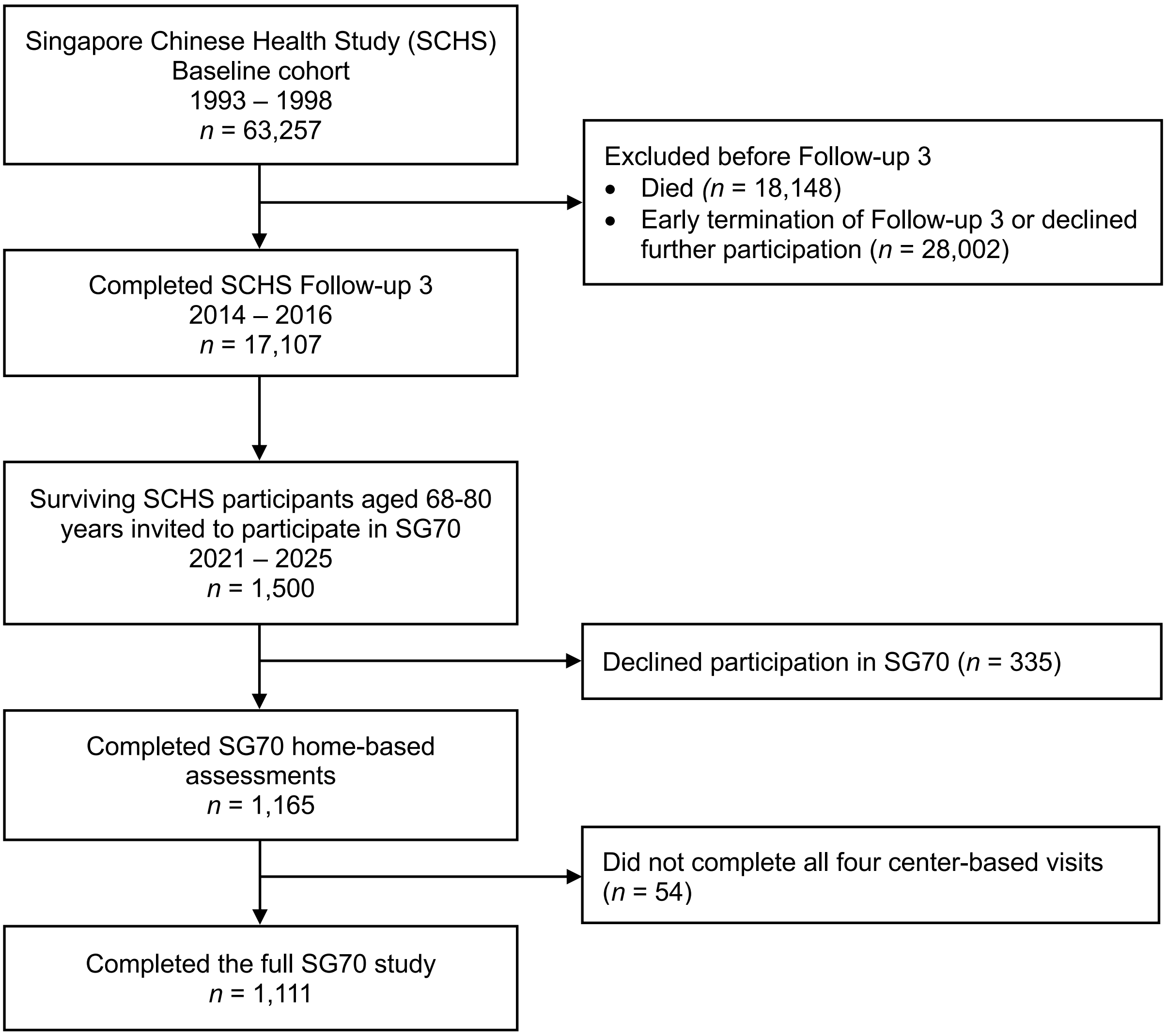



**Supplementary Fig. 7: Participant flow through SG70.** Flow diagram showing participant selection from the Singapore Chinese Health Study (SCHS) and completion of the SG70 home-based and center-based assessments.

**Supplementary Table 1. Overview of assessments and biospecimen resources available in SG70.**

| **Questionnaires** | ***n*** |
| --- | --- |
| Biodata | 1,165 |
| Subjective memory and cognitive complaints | 1,165 |
| Hearing and vision | 1,165 |
| Sleep | 1,165 |
| Smoking | 1,165 |
| Alcohol consumption | 1,165 |
| Medical history | 1,165 |
| Diet (food frequency questionnaire) | 1,165 |
| Oral health | 1,165 |
| Symptoms (smell and taste, swallow, skin, respiration, knee pain, and foot pain) | 1,165 |
| Medications and supplements | 1,165 |
| Social integration (community, work environment, social network, and family support) | 1,165 |
| Financial well-being (income, wealth, and housing) | 1,165 |
| Productive aging (paid work, learning and skill development, family caring, volunteerism, and leisure) | 1,165 |
| **Instruments** | |
| Quick Dementia Rating System[1] | 1,165 |
| Mini-Mental State Examination[2] | 1,164 |
| 15-item Geriatric Depression Scale**[3]** | 1,165 |
| Duke Social Support and Stress Scale (social support component)[4] | 1,165 |
| SARC-F[5] | 1,165 |
| FRAIL scale[6] | 1,165 |
| Comprehensive Frailty Assessment Instrument (Chinese version)[7] | 1,165 |
| Barthel Index for basic activities of daily living[8] | 1,165 |
| Lawton instrumental activities of daily living scale[9] | 1,165 |
| EQ-5D-3L quality of life questionnaire[10] | 1,165 |
| SF-12 quality of life version 2[11] | 1,165 |
| **Neurocognitive assessments[12]** | |
| *Learning and memory* | |
| Rey Auditory Verbal Learning Test (immediate, delayed, and recognition) | 1,164 |
| *Attention* | |
| Digit Span (forward and backward) | 1,165 |
| *Visuospatial* | |
| Block Design | 1,164 |
| *Visual memory* | |
| Brief Visuospatial Memory Test-Revised (immediate and delayed) | 1,165 |
| *Language* | |
| Boston Naming Test | 1,154 |
| *Executive function* | |
| Color Trials Test 2 | 1,123 |
| Design Fluency[13] | 1,148 |
| *Processing speed* | |
| Color Trials Test 1 | 1,148 |
| Symbol Digit Modalities Test (written)[14] | 1,151 |
| Symbol Digit Modalities Test (oral)[14] | 1,150 |
| **Physical measures and performance** | |
| Blood pressure (mmHg) and heart rate (bpm) | 1,130 |
| Weight (kg), height (m), and body mass index ($kg/m^2$) | 1,165 |
| Waist circumference (cm) | 1,164 |
| Hip circumference (cm) | 1,164 |
| Calf circumference (cm) | 1,162 |
| Handgrip strength (kg) | 1,162 |
| Timed up and go test[15] (seconds) | 1,143 |

**Supplementary Table 1. Overview of assessments and biospecimen resources available in SG70.**

| | |
|---|---|
| Gait speed (m/s) | 1,143 |
| Short Physical Performance Battery | 1,133 |
| Knee extension strength (kg) and force (newtons) | 1,161 |
| Foot inspection | 1,133 |
| **Hearing and vision** | |
| Pure tone audiometry (completed) | 1,109 |
| Visual acuity (logMAR) and contrast sensitivity test | 1,155 |
| **Imaging** | |
| Brain MRI (volume, white matter, functional network integrity, and cerebrovascular burden) | 1,037 |
| Transthoracic echocardiogram and strain echocardiography | 1,130 |
| Pulse wave analysis and carotid-femoral pulse wave velocity | 1,130 |
| Carotid artery echo-tracking | 1,129 |
| Carotid intima-media thickness | 1,128 |
| Cardio-ankle vascular index | 1,096 |
| Ankle-brachial index | 1,096 |
| Toe-brachial index | 1,087 |
| Liver transient elastography (FibroScan) | 1,108 |
| Dual-energy x-ray absorptiometry (DXA) scan (bone, muscle, and fat distribution) | 1,097 |
| Calcaneal heel mineral density ultrasound (OsteoSys) | 688 |
| Bioimpedance analysis (InBody) | 969 |
| Intraoral scan | 1,099 |
| **Others** | |
| Lung spirometry | 1,081 |
| Advanced glycation endproducts (AGEs) reader | 1,125 |
| Skin physiological markers (pH, elasticity, moisture, sebum, transepidermal water loss, and skin tapings) | 1,075 |
| **Wearable health tracker** | |
| Oura ring and app data | 1,164 |
| **Biospecimens stored** | |
| Blood | |
| Platelet-poor plasma | 1,101 |
| Platelet-rich plasma | 1,101 |
| Peripheral blood mononuclear cells | 1,100 |
| Buffy coat | 981 |
| EDTA Plasma | 981 |
| Serum | 984 |
| Urine | 914 |
| Stool | 1,076 |
| Saliva, mouthwash, and buccal swab | 1,101 |

logMAR, logarithm of the minimum angle of resolution; MRI, magnetic resonance imaging; EDTA, ethylenediaminetetraacetic acid.

**Supplementary Table 2. Associations between Dietary Approaches to Stop Hypertension (DASH) scores measured at three time points and intrinsic capacity and its constituent domains ($n$ = 885).**

| Dietary assessment time point | Outcome | Standardized β | 95% CI | *P* value | FDR-adjusted *P* |
| --- | --- | --- | --- | --- | --- |
| **Baseline DASH (1993-1998)** | Intrinsic capacity | 0.057 | -0.008 to 0.122 | 0.0874 | 0.1311 |
| | Cognition | 0.020 | -0.043 to 0.083 | 0.5352 | 0.6423 |
| | Locomotion | 0.011 | -0.057 to 0.079 | 0.7434 | 0.8364 |
| | Vitality | 0.060 | -0.008 to 0.127 | 0.0818 | 0.1311 |
| | Sensory | 0.053 | -0.014 to 0.121 | 0.1215 | 0.1562 |
| | Psychological | 0.009 | -0.060 to 0.077 | 0.8060 | 0.8534 |
| **Follow-up 3 DASH (2014-2016)** | Intrinsic capacity | 0.120 | 0.055 to 0.184 | 2.70E-04 | 0.0014 |
| | Cognition | -0.002 | -0.066 to 0.062 | 0.9551 | 0.9551 |
| | Locomotion | 0.077 | 0.009 to 0.145 | 0.0261 | 0.0522 |
| | Vitality | 0.109 | 0.042 to 0.175 | 0.0013 | 0.0040 |
| | Sensory | 0.056 | -0.012 to 0.124 | 0.1072 | 0.1484 |
| | Psychological | 0.103 | 0.033 to 0.172 | 0.0037 | 0.0095 |
| **SG70 DASH (2021-2025)** | Intrinsic capacity | 0.186 | 0.123 to 0.249 | 8.23E-09 | 1.48E-07 |
| | Cognition | 0.060 | -0.003 to 0.123 | 0.0620 | 0.1116 |
| | Locomotion | 0.121 | 0.054 to 0.188 | 4.14E-04 | 0.0015 |
| | Vitality | 0.120 | 0.055 to 0.185 | 3.17E-04 | 0.0014 |
| | Sensory | 0.089 | 0.022 to 0.156 | 0.0093 | 0.0209 |
| | Psychological | 0.141 | 0.073 to 0.209 | 5.19E-05 | 4.67E-04 |

Values are standardized regression coefficients (β), adjusted for age at the corresponding dietary assessment, sex, education level, smoking status, alcohol consumption and housing type. Benjamini-Hochberg FDR correction was applied across all 18 associations. CI, confidence interval; FDR, false discovery rate.

**Supplementary Table 3. Clinical and laboratory measures across long-term Dietary Approaches to Stop Hypertension (DASH) dietary trajectory groups.**

| Variable | *n* | Mean z-score by DASH trajectory | | | | *F* | *P* value | FDR-adjusted *P* |
|---|---|---|---|---|---|---|---|---|
| | | **Persistently low** | **High-to-low** | **Low-to-high** | **Persistently high** | | | |
| Vitamin B12† | 695 | -0.291 | -0.101 | 0.107 | 0.318 | 7.49 | 6.15E-05 | **0.00258** |
| Smoking status† | 733 | 0.429 | 0.003 | -0.132 | -0.227 | 7.25 | 8.46E-05 | **0.00258** |
| Eosinophils number† | 759 | 0.323 | 0.082 | -0.179 | -0.194 | 6.75 | 1.70E-04 | **0.00346** |
| Chloride† | 695 | 0.231 | 0.032 | -0.074 | -0.178 | 6.09 | 4.28E-04 | **0.00652** |
| Eosinophils percent† | 759 | 0.313 | 0.074 | -0.168 | -0.186 | 5.77 | 6.70E-04 | **0.00817** |
| Sodium† | 695 | 0.149 | 0.083 | -0.094 | -0.148 | 5.46 | 0.00103 | **0.0105** |
| Phosphorus† | 695 | -0.452 | 0.056 | 0.079 | 0.237 | 5.14 | 0.00161 | **0.0140** |
| Pulse† | 753 | 0.226 | -0.003 | -0.111 | -0.033 | 4.77 | 0.00266 | **0.0203** |
| Blood urea nitrogen† | 695 | -0.072 | -0.094 | 0.176 | -0.075 | 4.46 | 0.00410 | **0.0257** |
| Platelet count† | 759 | -0.005 | 0.063 | 0.054 | -0.243 | 4.44 | 0.00421 | **0.0257** |
| Total protein† | 695 | 0.010 | 0.132 | -0.179 | 0.073 | 4.04 | 0.00732 | **0.0406** |
| Serum folate† | 695 | -0.158 | -0.091 | 0.086 | 0.190 | 3.83 | 0.00979 | **0.0498** |
| Body mass index | 767 | 0.016 | -0.021 | 0.033 | -0.042 | 0.20 | 0.897 | 0.955 |
| Diastolic blood pressure | 753 | 0.238 | -0.025 | -0.085 | -0.055 | 1.86 | 0.135 | 0.357 |
| Systolic blood pressure | 753 | 0.053 | -0.029 | 0.039 | -0.083 | 0.80 | 0.495 | 0.657 |
| Basophils number | 759 | 0.027 | 0.105 | -0.023 | -0.211 | 2.56 | 0.054 | 0.193 |
| Ferritin | 695 | 0.148 | 0.061 | -0.135 | -0.024 | 1.60 | 0.188 | 0.409 |
| High-density lipoprotein (HDL) cholesterol | 766 | -0.274 | -0.010 | 0.077 | 0.185 | 1.03 | 0.380 | 0.565 |
| Iron | 695 | 0.076 | 0.018 | -0.010 | -0.103 | 0.18 | 0.908 | 0.955 |
| Lymphocytes number | 759 | -0.034 | 0.106 | -0.065 | -0.049 | 2.06 | 0.104 | 0.316 |
| Monocytes number | 759 | 0.187 | 0.014 | -0.056 | -0.139 | 1.16 | 0.324 | 0.521 |
| Neutrophils number | 759 | 0.109 | 0.021 | -0.027 | -0.122 | 0.94 | 0.420 | 0.583 |
| Albumin | 767 | -0.160 | 0.069 | 0.011 | 0.022 | 1.44 | 0.229 | 0.437 |
| Calcium | 695 | -0.064 | 0.093 | -0.045 | -0.025 | 1.00 | 0.393 | 0.571 |
| Creatinine | 765 | 0.268 | -0.101 | 0.029 | -0.168 | 1.60 | 0.187 | 0.409 |
| Globulin | 695 | 0.104 | 0.085 | -0.178 | 0.059 | 3.54 | 0.014 | 0.063 |
| Glucose | 695 | -0.008 | -0.061 | 0.062 | 0.009 | 0.69 | 0.556 | 0.706 |
| Total bilirubin | 695 | 0.023 | -0.047 | 0.021 | 0.027 | 1.17 | 0.321 | 0.521 |
| Triglycerides | 766 | 0.151 | 0.065 | -0.165 | 0.024 | 3.70 | 0.012 | 0.055 |
| Uric acid | 765 | 0.264 | -0.064 | -0.002 | -0.176 | 1.27 | 0.283 | 0.493 |
| Total cholesterol | 766 | -0.148 | 0.067 | 0.025 | -0.017 | 0.68 | 0.567 | 0.706 |
| Total iron-binding capacity | 695 | -0.092 | 0.017 | 0.003 | 0.062 | 0.15 | 0.932 | 0.958 |
| Basophils percent | 759 | -0.051 | 0.074 | 0.021 | -0.142 | 1.45 | 0.226 | 0.437 |
| C-reactive protein | 767 | 0.134 | -0.057 | -0.048 | 0.059 | 1.41 | 0.238 | 0.439 |
| Glycohemoglobin (HbA1c) | 758 | 0.082 | -0.036 | -0.008 | -0.006 | 0.22 | 0.885 | 0.955 |
| Hematocrit | 759 | 0.146 | 0.057 | -0.122 | -0.044 | 1.22 | 0.300 | 0.508 |
| Hemoglobin | 759 | 0.127 | 0.073 | -0.123 | -0.052 | 1.63 | 0.180 | 0.409 |
| Lymphocytes percent | 759 | -0.138 | 0.028 | -0.003 | 0.116 | 0.25 | 0.859 | 0.953 |

**Supplementary Table 3. Clinical and laboratory measures across long-term Dietary Approaches to Stop Hypertension (DASH) dietary trajectory groups.**

| Variable | *n* | Mean z-score by DASH trajectory | | | | *F* | *P* value | FDR-adjusted *P* |
|---|---|---|---|---|---|---|---|---|
| | | **Persistently low** | **High-to-low** | **Low-to-high** | **Persistently high** | | | |
| Mean cell hemoglobin concentration | 759 | -0.019 | 0.070 | -0.042 | -0.037 | 1.67 | 0.171 | 0.409 |
| Mean cell hemoglobin | 759 | -0.054 | 0.035 | 0.019 | -0.050 | 0.76 | 0.518 | 0.672 |
| Mean cell volume | 759 | -0.063 | 0.015 | 0.041 | -0.042 | 0.46 | 0.710 | 0.827 |
| Monocytes percent | 759 | 0.103 | -0.037 | -0.008 | -0.031 | 0.10 | 0.958 | 0.958 |
| Mean platelet volume | 749 | 0.042 | -0.112 | 0.024 | 0.136 | 1.88 | 0.132 | 0.357 |
| Neutrophils percent | 759 | 0.022 | -0.038 | 0.047 | -0.045 | 0.45 | 0.718 | 0.827 |
| Transferrin saturation | 695 | 0.127 | -0.008 | 0.004 | -0.134 | 0.41 | 0.744 | 0.841 |
| Red blood cell count | 759 | 0.172 | 0.020 | -0.117 | -0.006 | 1.10 | 0.348 | 0.542 |
| Red cell distribution width | 759 | 0.177 | -0.027 | -0.057 | -0.037 | 2.11 | 0.098 | 0.316 |
| Alkaline phosphatase | 695 | 0.017 | 0.040 | -0.105 | 0.105 | 1.50 | 0.214 | 0.435 |
| Aspartate aminotransferase | 767 | 0.053 | 0.036 | -0.097 | 0.062 | 1.08 | 0.356 | 0.542 |
| Alanine aminotransferase | 767 | -0.026 | 0.095 | -0.090 | 0.017 | 1.74 | 0.157 | 0.400 |
| Bicarbonate | 695 | -0.026 | -0.063 | -0.019 | 0.192 | 1.37 | 0.250 | 0.449 |
| Potassium | 695 | -0.024 | -0.072 | 0.081 | 0.012 | 0.86 | 0.464 | 0.629 |
| Lactate dehydrogenase | 695 | -0.165 | -0.010 | 0.047 | 0.111 | 0.97 | 0.405 | 0.574 |
| White blood cell count | 759 | 0.126 | 0.070 | -0.072 | -0.153 | 2.61 | 0.050 | 0.191 |
| Low-density lipoprotein (LDL) cholesterol | 767 | -0.128 | 0.046 | 0.079 | -0.107 | 1.54 | 0.203 | 0.426 |
| N-terminal pro-brain natriuretic peptide (NT-proBNP) | 767 | 0.189 | -0.066 | -0.069 | 0.058 | 2.09 | 0.101 | 0.316 |
| Urine creatinine | 764 | 0.223 | 0.001 | -0.008 | -0.250 | 2.00 | 0.113 | 0.327 |
| Urine albumin | 763 | 0.114 | -0.050 | -0.014 | -0.002 | 0.46 | 0.707 | 0.827 |
| Urine albumin-to-creatinine ratio | 763 | 0.015 | -0.049 | 0.002 | 0.081 | 0.48 | 0.696 | 0.827 |
| Comorbidity index | 767 | 0.066 | -0.022 | 0.012 | -0.056 | 0.13 | 0.944 | 0.958 |
| Self-health index | 767 | 0.079 | 0.059 | -0.010 | -0.196 | 3.04 | 0.028 | 0.115 |

[†] Variables displayed in Fig. 3d, listed in heatmap order. Group means are unadjusted z-scores relative to the analytic sample mean for each variable. Sample sizes vary with data availability. Omnibus *F*-tests assess differences across the four trajectory groups after adjustment for age and sex. Bold values indicate FDR-adjusted $P < 0.05$ after Benjamini-Hochberg correction across all 61 tests. FDR, false discovery rate.

**Supplementary Table 4. Age-adjusted positive associations of LinAge3 principal components (PCs) with intrinsic capacity, its constituent domains and cognitive processing speed displayed in Fig. 5a.**

| PC | Outcome | *n* | Standardized β | *P* value | FDR-adjusted *P* |
|---|---|---|---|---|---|
| PC1M | Intrinsic capacity | 513 | 0.226 | 1.01E-07 | 2.36E-06 |
| PC1M | Locomotion | 513 | 0.242 | 2.80E-08 | 9.79E-07 |
| PC1M | Vitality | 513 | 0.252 | 4.52E-09 | 3.17E-07 |
| PC1M | Psychological well-being | 513 | 0.119 | 0.00824 | 0.0444 |
| PC1M | Written SDMT | 514 | 0.165 | 1.40E-04 | 0.00245 |
| PC2M | Written SDMT | 514 | 0.130 | 0.00222 | 0.0173 |
| PC5M | Intrinsic capacity | 513 | 0.122 | 0.00364 | 0.0250 |
| PC5M | Sensory function | 513 | 0.117 | 0.00678 | 0.0395 |
| PC9M | Vitality | 513 | 0.147 | 5.66E-04 | 0.00566 |
| PC2F | Intrinsic capacity | 596 | 0.222 | 1.35E-08 | 1.32E-06 |
| PC2F | Locomotion | 596 | 0.168 | 2.26E-05 | 7.37E-04 |
| PC2F | Sensory function | 596 | 0.144 | 3.65E-04 | 0.00893 |
| PC2F | Written SDMT | 579 | 0.193 | 6.85E-07 | 3.36E-05 |
| PC10F | Vitality | 596 | 0.126 | 0.00179 | 0.0351 |

Only positive associations with FDR-adjusted $P < 0.05$ displayed in Fig. 5a are reported. Functional outcomes were sign-reversed before model fitting. Positive standardized coefficients ($\beta$) therefore indicate poorer function with increasing PC score. Benjamini-Hochberg FDR correction was applied separately across all 70 tested associations in men and 98 in women. M, male; F, female; SDMT, Symbol Digit Modalities Test; FDR, false discovery rate.

**Supplementary Table 5. Age-adjusted clinical associations of NHANES-derived PC1M and PC2F in NHANES and SG70.**

| Clinical outcome | *n* | Cases | β (95% CI) | *P* value | FDR-adjusted *P* |
|---|---|---|---|---|---|
| **NHANES men – NHANES PC1M** | | | | | |
| Poor health | 3,795 | – | 0.428 (0.386 to 0.470) | 6.30E-85 | **9.45E-84** |
| Diabetes | 3,746 | 328 | 1.211 (1.060 to 1.363) | 4.20E-55 | **3.15E-54** |
| Hypertension | 3,726 | 963 | 0.771 (0.657 to 0.886) | 1.11E-39 | **5.55E-39** |
| Kidney disease | 3,365 | 90 | 1.064 (0.876 to 1.252) | 1.75E-28 | **6.56E-28** |
| Arthritis | 3,371 | 704 | 0.220 (0.110 to 0.330) | 9.30E-05 | **1.39E-04** |
| Heart attack | 3,368 | 196 | 0.498 (0.345 to 0.652) | 1.89E-10 | **4.05E-10** |
| Asthma | 3,796 | 333 | 0.275 (0.129 to 0.420) | 2.12E-04 | **2.89E-04** |
| Stroke | 3,369 | 96 | 0.583 (0.389 to 0.778) | 4.26E-09 | **8.00E-09** |
| Congestive heart failure | 3,363 | 106 | 0.748 (0.568 to 0.929) | 4.33E-16 | **1.30E-15** |
| Hip fracture | 3,373 | 42 | 0.190 (-0.158 to 0.538) | 0.285 | 0.305 |
| Angina | 3,360 | 135 | 0.342 (0.160 to 0.525) | 2.40E-04 | **3.00E-04** |
| Chronic bronchitis | 3,366 | 136 | 0.297 (0.101 to 0.493) | 0.003 | **0.003** |
| Coronary heart disease | 3,358 | 186 | 0.592 (0.436 to 0.748) | 1.11E-13 | **2.76E-13** |
| Cancer | 3,372 | 260 | 0.041 (-0.116 to 0.198) | 0.610 | 0.610 |
| Emphysema | 3,369 | 62 | 0.496 (0.258 to 0.733) | 4.38E-05 | **7.31E-05** |
| **SG70 men – NHANES PC1M** | | | | | |
| Poor health | 543 | – | 0.128 (0.042 to 0.213) | 0.004 | **0.007** |
| Diabetes | 543 | 162 | 0.594 (0.394 to 0.793) | 5.51E-09 | **5.51E-08** |
| Hypertension | 543 | 364 | 0.579 (0.356 to 0.803) | 3.92E-07 | **1.96E-06** |
| Arthritis | 543 | 134 | 0.053 (-0.144 to 0.250) | 0.601 | 0.601 |
| Heart attack | 543 | 91 | 0.539 (0.321 to 0.757) | 1.22E-06 | **4.07E-06** |
| Asthma | 543 | 26 | -0.199 (-0.640 to 0.242) | 0.377 | 0.418 |
| Stroke | 543 | 32 | 0.208 (-0.127 to 0.543) | 0.224 | 0.280 |
| Angina | 543 | 45 | 0.344 (0.067 to 0.620) | 0.015 | **0.025** |
| Coronary heart disease | 543 | 82 | 0.449 (0.228 to 0.671) | 7.04E-05 | **1.76E-04** |
| Cancer | 543 | 62 | 0.302 (0.053 to 0.551) | 0.017 | **0.025** |
| **NHANES women – NHANES PC2F** | | | | | |
| Poor health | 4,082 | – | 0.273 (0.244 to 0.302) | 8.57E-73 | **1.29E-71** |
| Diabetes | 4,041 | 310 | 1.014 (0.886 to 1.143) | 4.39E-54 | **3.29E-53** |
| Hypertension | 4,064 | 1095 | 0.489 (0.409 to 0.570) | 1.08E-32 | **5.38E-32** |
| Kidney disease | 3,651 | 80 | 0.409 (0.202 to 0.617) | 1.11E-04 | **3.01E-04** |
| Arthritis | 3,656 | 954 | 0.167 (0.082 to 0.253) | 1.21E-04 | **3.01E-04** |
| Heart attack | 3,655 | 87 | 0.389 (0.166 to 0.612) | 6.13E-04 | **0.001** |
| Asthma | 4,083 | 505 | 0.158 (0.067 to 0.249) | 6.59E-04 | **0.001** |
| Stroke | 3,657 | 88 | 0.385 (0.168 to 0.602) | 5.01E-04 | **0.001** |
| Congestive heart failure | 3,647 | 74 | 0.668 (0.427 to 0.910) | 5.75E-08 | **2.16E-07** |
| Hip fracture | 3,657 | 22 | 0.266 (-0.147 to 0.679) | 0.208 | 0.222 |
| Angina | 3,643 | 107 | 0.257 (0.053 to 0.462) | 0.014 | **0.020** |
| Chronic bronchitis | 3,650 | 281 | 0.123 (0.003 to 0.244) | 0.045 | 0.056 |
| Coronary heart disease | 3,640 | 87 | 0.246 (0.021 to 0.471) | 0.032 | **0.043** |
| Cancer | 3,654 | 291 | -0.107 (-0.237 to 0.024) | 0.109 | 0.126 |
| Emphysema | 3,656 | 49 | -0.047 (-0.359 to 0.266) | 0.769 | 0.769 |
| **SG70 women – NHANES PC2F** | | | | | |
| Poor health | 622 | – | 0.036 (-0.043 to 0.115) | 0.369 | 0.619 |
| Diabetes | 622 | 143 | 0.729 (0.526 to 0.933) | 2.08E-12 | **1.67E-11** |
| Hypertension | 622 | 350 | 0.282 (0.115 to 0.450) | 9.63E-04 | **0.004** |
| Arthritis | 622 | 276 | 0.131 (-0.028 to 0.290) | 0.107 | 0.285 |
| Heart attack | 622 | 29 | 0.161 (-0.203 to 0.524) | 0.387 | 0.619 |
| Asthma | 622 | 28 | -0.034 (-0.416 to 0.349) | 0.862 | 0.862 |
| Stroke | 622 | 22 | -0.051 (-0.486 to 0.383) | 0.818 | 0.862 |
| Cancer | 622 | 66 | 0.033 (-0.221 to 0.286) | 0.799 | 0.862 |

All estimable associations are reported, including those not displayed in Fig. 5c. SG70 participants were scored by projection onto NHANES-derived PC1M in men and PC2F in women. Estimates are adjusted for chronological age and expressed per 1-standard-deviation increase in principal component (PC) score. $\beta$ denotes the log odds ratio for binary conditions and the standardized regression coefficient for self-rated health, coded so that higher values indicate poorer health. Cases indicate the number of participants reporting each condition (–, not applicable). Bold values indicate FDR-adjusted $P < 0.05$ after Benjamini-Hochberg correction within each cohort and sex (15 outcomes in each NHANES group, 10 in SG70 men and eight in SG70 women). CI, confidence interval. FDR, false discovery rate.

**Supplementary Table 6. Cause-specific mortality associations of NHANES biological aging axes.**

| **Cause of death** | ***n*** | **Deaths** | **HR (95% CI)** | ***P* value** | **FDR-adjusted *P*** |
|---|---|---|---|---|---|
| **Men – NHANES PC1 – 0-5 years after examination** | | | | | |
| Heart disease | 3,800 | 58 | 2.587 (2.160 to 3.099) | 5.39E-25 | **3.23E-24** |
| Cancer | 3,800 | 57 | 1.599 (1.248 to 2.048) | 2.07E-04 | **3.10E-04** |
| Chronic respiratory disease | 3,800 | 12 | 1.502 (0.844 to 2.671) | 0.166 | 0.166 |
| Stroke | 3,800 | 20 | 1.496 (0.951 to 2.353) | 0.081 | 0.098 |
| Diabetes | 3,800 | 9 | 3.999 (2.554 to 6.263) | 1.38E-09 | **4.15E-09** |
| Other causes of death | 3,800 | 44 | 1.915 (1.484 to 2.472) | 6.03E-07 | **1.21E-06** |
| **Men – NHANES PC1 – 10-20 years after examination** | | | | | |
| Heart disease | 3,307 | 153 | 1.733 (1.462 to 2.054) | 2.35E-10 | **1.88E-09** |
| Cancer | 3,307 | 117 | 1.350 (1.067 to 1.709) | 0.012 | **0.020** |
| Chronic respiratory disease | 3,307 | 30 | 1.296 (0.809 to 2.076) | 0.281 | 0.371 |
| Stroke | 3,307 | 20 | 1.099 (0.585 to 2.065) | 0.769 | 0.769 |
| Alzheimer's disease | 3,307 | 23 | 1.310 (0.766 to 2.239) | 0.324 | 0.371 |
| Diabetes | 3,307 | 22 | 2.225 (1.530 to 3.236) | 2.86E-05 | **7.63E-05** |
| Kidney disease | 3,307 | 13 | 1.985 (1.188 to 3.316) | 0.009 | **0.018** |
| Other causes of death | 3,307 | 153 | 1.533 (1.269 to 1.852) | 9.28E-06 | **3.71E-05** |
| **Women – NHANES PC2 – 0-5 years after examination** | | | | | |
| Heart disease | 4,084 | 30 | 1.919 (1.334 to 2.760) | 4.44E-04 | **0.001** |
| Cancer | 4,084 | 39 | 1.230 (0.885 to 1.710) | 0.217 | 0.217 |
| Other causes of death | 4,084 | 24 | 1.522 (1.007 to 2.299) | 0.046 | 0.069 |
| **Women – NHANES PC2 – 10-20 years after examination** | | | | | |
| Heart disease | 3,752 | 98 | 1.821 (1.467 to 2.261) | 5.57E-08 | **5.02E-07** |
| Cancer | 3,752 | 81 | 1.142 (0.903 to 1.445) | 0.269 | 0.346 |
| Chronic respiratory disease | 3,752 | 32 | 0.730 (0.481 to 1.108) | 0.139 | 0.209 |
| Stroke | 3,752 | 30 | 1.491 (1.003 to 2.218) | 0.049 | 0.109 |
| Alzheimer's disease | 3,752 | 32 | 1.124 (0.729 to 1.732) | 0.598 | 0.673 |
| Diabetes | 3,752 | 23 | 1.747 (1.136 to 2.687) | 0.011 | **0.033** |
| Influenza and pneumonia | 3,752 | 9 | 1.054 (0.489 to 2.272) | 0.893 | 0.893 |
| Kidney disease | 3,752 | 10 | 3.389 (1.858 to 6.183) | 6.94E-05 | **3.12E-04** |
| Other causes of death | 3,752 | 148 | 1.177 (0.978 to 1.416) | 0.085 | 0.152 |

Hazard ratios (HRs) are reported per 1-standard-deviation increase in principal component (PC) score from cause-specific Cox models adjusted for baseline age. *n* denotes the number of participants at risk at the start of each follow-up window. All estimable associations with at least nine deaths from the specified cause are shown, including those omitted from Fig. 5c. Bold values indicate FDR-adjusted $P < 0.05$ after Benjamini-Hochberg correction within each sex and follow-up window. CI, confidence interval; FDR, false discovery rate.

**Supplementary Table 7. Age-adjusted associations of NHANES-derived PC1M and PC2F with continuous cardiovascular measures in SG70.**

| Outcome | *n* | β (95% CI) | *P* value | FDR-adjusted *P* |
| --- | --- | --- | --- | --- |
| **Men (PC1M)** | | | | |
| GLS (percentage points) | 477 | 0.564 (0.335 to 0.794) | 1.86E-06 | **1.49E-05** |
| cfPWV (m/s) | 508 | 0.362 (0.163 to 0.560) | 3.83E-04 | **0.00102** |
| Bilateral mean CAVI | 488 | 0.131 (0.029 to 0.234) | 0.0121 | **0.0161** |
| ABI | 503 | -0.0195 (-0.0286 to -0.0103) | 3.32E-05 | **1.33E-04** |
| **Women (PC2F)** | | | | |
| GLS (percentage points) | 565 | 0.246 (0.072 to 0.420) | 0.00565 | **0.00904** |
| cfPWV (m/s) | 584 | 0.266 (0.115 to 0.416) | 5.79E-04 | **0.00116** |
| Bilateral mean CAVI | 541 | 0.064 (-0.016 to 0.144) | 0.117 | 0.134 |
| ABI | 548 | -0.0036 (-0.0096 to 0.0023) | 0.229 | 0.229 |

Coefficients (β) represent differences in the original outcome units per 1-standard-deviation increase in principal component (PC) score. A positive β for global longitudinal strain (GLS) indicates less negative strain. Bold values indicate FDR-adjusted $P < 0.05$ after Benjamini-Hochberg correction across all eight associations. ABI, ankle-brachial index; CAVI, cardio-ankle vascular index; cfPWV, carotid-femoral pulse wave velocity; CI, confidence interval; FDR, false discovery rate.

**Supplementary Table 8. Baseline characteristics at Singapore Chinese Health Study recruitment (1993-1998) of participants who subsequently completed the SG70 home-based assessments ($n$ = 1,165).**

| | |
| --- | --- |
| Age (years) (mean ± SD) | 47.5 ± 2.2 |
| Female sex (%) | 622 (53.4%) |
| **Level of education ($n$ = 1,165)** | |
| No formal education (%) | 33 (2.8%) |
| Primary school (%) | 351 (30.1%) |
| Secondary school or higher (%) | 781 (67.0%) |
| **History of smoking ($n$ = 1,165)** | |
| Never smoker (%) | 979 (84.0%) |
| Former smoker (%) | 81 (7.0%) |
| Current smoker (%) | 105 (9.0%) |
| **History of alcohol consumption ($n$ = 1,165)** | |
| No (%) | 877 (75.3%) |
| Monthly (%) | 129 (11.1%) |
| Weekly (%) | 135 (11.6%) |
| Daily (%) | 24 (2.1%) |
| **Baseline dietary indices (mean ± SD)** | |
| Dietary Approaches to Stop Hypertension (DASH) score ($n$ = 990)[†] | 20.7 ± 4.7 |
| alternative Healthy Eating Index-2010 (AHEI-2010) ($n$ = 1,165) | 51.6 ± 7.7 |
| alternate Mediterranean diet (aMED) ($n$ = 1,165) | 4.6 ± 1.6 |
| Plant-based Diet Index (PDI) ($n$ = 1,165) | 41.1 ± 5.5 |
| healthful Plant-based Diet Index (hPDI) ($n$ = 1,165) | 45.5 ± 5.6 |
| Planetary Health Diet (PHD) ($n$ = 1,165) | 58.6 ± 9.1 |
| Comprehensive Dietary Antioxidant Index (CDAI) ($n$ = 1,165) | 1.5 ± 4.6 |
| Vitamin C Equivalent Antioxidant Capacity (VCEAC) ($n$ = 1,161) | 556.4 ± 722.4 |

[†] Baseline DASH scores are summarized for the 990 participants with scores at all three dietary assessments. SD, standard deviation.
